# Long COVID is associated with persistent alterations in global and SARS-CoV-2-specific T-cell immunity

**DOI:** 10.64898/2026.12.04.26369644

**Authors:** George Koutsoudakis, Carla Martín Pérez, Cèlia Torres, Rebeca Santano, Sara Corral, Daniela Modena, Brian Silva, Diana Barrios, Anna Ramírez-Morros, Alex Almuedo, Josep Vidal-Alaball, Anna Ruiz-Comellas, Otavio Ranzani, Diana Puente, Ruth Aguilar, LongCOVICAT consortium, Anna Berenguera, Carlota Dobaño, Gemma Moncunill

## Abstract

Clinical recovery following acute SARS-CoV-2 infection is heterogeneous, with a substantial proportion of individuals developing Long COVID (LC) that may manifest as continuous, relapsing-remitting, or progressive disease states. LC has been associated with immune dysregulation, yet distinct long-term patterns of T-cell remodeling and immune coordination remain incompletely understood. We profiled peripheral T-cell populations approximately 1.5 years after infection in 181 individuals with LC and 45 recovered controls (RC) matched for demographic and clinical characteristics. High-dimensional spectral cytometry and activation-induced marker (AIM) assays were combined with integrative analyses incorporating cytokine levels, antibody responses, and clinical symptoms. LC was characterized by a broad shift toward CD4⁺ and naïve/early-memory T-cells, together with lower frequencies of CD8⁺ and activated/cytotoxic effector-memory populations. These alterations were associated with persistent symptoms and were accentuated in individuals reporting specific clinical manifestations. SARS-CoV-2-specific T-cell responses were also altered. LC participants had lower MN-specific Th1 and regulatory CD4⁺ T-cell responses than RC participants, and the relationship between these populations differed by group: responses were inversely associated in RC but tended to increase in parallel in LC. Among RC participants, frequencies of PD-1⁺ CD4⁺ and CD8⁺ T-cells after S stimulation were higher early after initial symptom onset and declined over time, whereas no comparable temporal decline was observed in LC. Despite these alterations, LC retained cellular-humoral coordination, as antigen-specific regulatory T-cell responses were positively correlated with SARS-CoV-2 antibody levels. Together, these findings demonstrate persistent reorganization of global and SARS-CoV-2-specific T-cell immunity in LC and reveal relationships between these immune alterations and the diverse clinical manifestations of LC.

## Introduction

Long COVID (LC) is a chronic condition characterized by persistent symptoms that continue or emerge after acute SARS-CoV-2 infection and represents a major long-term consequence of the COVID-19 pandemic. The World Health Organization (WHO) estimates that approximately 6% of people who have had COVID-19 develop LC, although prevalence estimates vary considerably across populations and pandemic periods^1^. Its clinical presentation is highly heterogeneous and encompasses symptoms involving multiple organ systems including fatigue, breathlessness, and cognitive dysfunction^2^. The pathophysiology of LC remains incompletely understood, although current evidence suggests that multiple, potentially overlapping pathways contribute to disease pathogenesis, including viral persistence^3^, immune dysregulation^4–8^, chronic inflammation^9–1112^, autoimmunity^12^, endothelial dysfunction^12,13^, reactivation of latent pathogens^14,15^, and alterations of tissue repair processes^16,17^. Irrespective of the underlying drivers, which are likely to be multiple and may differ between individuals and their symptoms, persistent deviations from immune homeostasis may contribute to the maintenance of LC symptoms^8,18^.

Accumulating evidence suggests that T-cell dysregulation is a prominent feature of LC, although the nature and extent of these alterations remain incompletely resolved^7,8,19^. Multiple studies have reported persistent changes in both global and SARS-CoV-2-specific T-cell compartments months to years after infection, including alterations in memory T-cell differentiation, sustained activation of cytotoxic and inflammatory pathways, and increased expression of inhibitory receptors commonly associated with chronic antigen exposure and T-cell exhaustion^4–8,18,20^. Beyond changes in individual cell populations, LC may also involve broader disruptions in adaptive immune coordination, characterized by altered relationships between cellular and humoral immune responses^8^. However, findings across cohorts have often been inconsistent, likely reflecting differences in study populations, limited sample sizes, time from the index infection, and the marked clinical heterogeneity of LC^6,21–24^. Consequently, the extent to which alterations in T-cell composition and SARS-CoV-2-specific T-cell responses contribute to distinct LC phenotypes and persist over the long term remains poorly understood.

Here, we used high-dimensional spectral cytometry and immunological integrative analyses to characterize T-cell alterations approximately 1.5 years after SARS-CoV-2 infection. We profiled peripheral T-cell populations, including SARS-CoV-2–specific responses, and integrated these data with soluble immune mediators, humoral responses, and clinical information from individuals with LC and matched recovered controls. This approach allowed us to assess how persistent immune alterations across multiple immune compartments relate to LC and its clinical manifestations.

## Materials and methods

### Study design, population, and setting

This study included 226 participants comprising 181 individuals with LC and 45 recovered controls (RC), recruited from two independent cohorts in Catalonia, Spain. LC participants were recruited between 2^nd^ October 2021 and 17^th^ November 2022 through the prospective LongCOVICAT study, a longitudinal cohort established to investigate the clinical and immunological mechanisms underlying LC (n = 426). Within the LongCOVICAT cohort, this study focused on participants followed at the Hospital Clínic study site in Barcelona, analyzing samples obtained at the first available study visit. Eligibility criteria for the LC group included (i) individuals of any age residing in Catalonia, and (ii) persistence of symptoms compatible with LC for at least 3 months following acute SARS-CoV-2 infection. For the present analysis, all participants fulfilled the WHO clinical case definition of post-COVID-19 condition, based on their clinical history and symptom assessment. Participants attended an initial study visit performed at least 3 months after acute SARS-CoV-2 infection, followed by study visits at months 3, 6, 12 and 24, during which peripheral blood samples were collected for immunological analyses. At each visit, participants completed standardized self-administered questionnaires to collect demographic and clinical information, including past SARS-CoV-2 infections, COVID-19 vaccination status, persistent symptoms (including those experienced during the previous 7 days), treatments, smoking status, and pre-existing and newly diagnosed comorbidities.

For the present study, 45 participants who had recovered from SARS-CoV-2 infection without developing persistent symptoms were selected as RC from the CovidCatCentral cohort, which followed primary healthcare workers from central Catalonia and has been described in detail elsewhere ^25,26^. Samples included in this analysis were collected between 23 September 2020 and 23 May 2024. RC were selected to resemble the LC group with respect to age, sex, baseline comorbidities, smoking status, vaccination history, number of documented SARS-CoV-2 infections, and time elapsed since symptom onset using a distribution-based weighting procedure (**Supplementary Text**).

Infections in the RC cohort were identified through passive case detection, with participants undergoing rRT-PCR and/or RDT testing after the onset of compatible symptoms or a known exposure. Asymptomatic infections were identified retrospectively by serology, as previously described^26^. In the LC cohort, the infection associated with LC onset was laboratory-confirmed by PCR, RDT, or serology in 109 participants (60.2%). Eight participants (4.4%) reported having been tested by a method other than the aforementioned, while no laboratory confirmation was available for 64 (35.4%). In these participants, infection was established based on a compatible clinical presentation when diagnostic testing was not widely available during 2020, as by WHO guidance^27^. In the LC cohort, SARS-CoV-2 reinfections during follow-up were determined by passive surveillance for case detection, using RT-PCR or RDT. Asymptomatic infections were identified retrospectively by serology as for the RC. For LC participants, time since initial symptom onset was calculated from the infection associated with the onset of Long COVID. For RC, it was calculated from the first SARS-CoV-2 infection.

### Sample collection

Peripheral venous blood was collected into lithium heparin tubes. Blood was processed according to standardized operating procedures within 4 h of collection. Plasma was separated by centrifugation, aliquoted, and stored at −80°C until serological and biomarker analyses. Peripheral blood mononuclear cells (PBMCs) were isolated by density-gradient centrifugation from heparinized whole blood, cryopreserved in liquid nitrogen, and stored until use at the ISGlobal Immune Response and Biomarker Core Facility.

### Thawing and recovery of cryopreserved PBMCs

PBMCs were thawed at 37°C and immediately transferred into pre-warmed TexMACS medium (Miltenyi Biotec) supplemented with 1% penicillin–streptomycin (Thermo Fisher Scientific) and Benzonase® nuclease (12.5 U/mL; Merck). Cells were washed twice with a pre-warmed medium (500 x g, 7 min, room temperature) to remove residual cryoprotectant (DMSO). Cell recovery and viability were determined using the Guava ViaCount assay according to the manufacturer’s instructions. PBMCs were resuspended in TexMACS medium supplemented with 1% penicillin–streptomycin at a final concentration of 2 × 10^6^ viable cells/mL and rested overnight (16–18 h) at 37°C in a humidified incubator with 5% CO_2_ before stimulation.

### Antigen-specific stimulation

Following overnight resting, PBMCs were washed, and cell recovery and viability were reassessed as described above. Only samples with a post-rest viability of ≥50% were included in the study. Cells were adjusted to 1 x 10^6^ viable cells in 200 μL of TexMACS medium supplemented with 1% penicillin–streptomycin and plated in 96-well U-bottom plates. Cells were stimulated with either medium alone (negative control, NC), 10 ug/mL phytohemagglutinin (PHA, Merk L8754-5MG) as a positive control, the SARS-CoV-2 spike (S) peptide pool (Miltenyi 130-127-951), or a combination of SARS-CoV-2 membrane (Miltenyi 130-126-702) and nucleocapsid (Miltenyi 130-126-698) (MN) peptide pools. Peptide pools were added at a final concentration of 1 μg/mL per peptide. S- and MN-stimulated conditions were used to assess SARS-CoV-2-specific T-cell responses by the activation-induced marker (AIM) assay whereas the NC was used for immunophenotypic analyses and for background subtraction to assess specific T-cells. After 24 h stimulation, 100 μL of supernatants were collected and cryopreserved at -80°C for quantification of secreted cytokines. Monensin (BioLegend) and anti-CD107a antibody were added directly to the culture wells to assess degranulation during the final 5 h of stimulation. Cells were incubated for a total of 24 h at 37°C in a humidified atmosphere containing 5% CO_2_. AIM responses were considered positive when the background-subtracted frequency calculated as the frequency in the S- or MN-stimulated condition minus that in the corresponding NC condition was ≥ 0.02%.

### Spectral flow cytometry staining and acquisition

Following stimulation, 20 mM EDTA was added to each well to dissociate cell aggregates. Cells were stained in the same 96-well U-bottom plates used for stimulation, and washed once with PBS and stained with Zombie NIR™ Fixable Viability Dye (BioLegend) for 20 min at room temperature in the dark. Following an additional wash with FACS wash buffer (PBS supplemented with 2% heat-inactivated fetal bovine serum), cells were incubated with the chemokine receptor antibody cocktail (CCR4, CCR6, CCR7, CXCR3, and CXCR5) for 15 min at 37°C, followed immediately by staining with the remaining surface antibody cocktail (**Supplementary Table 1**) for 30 min at 4°C in the dark. Cells were subsequently washed twice with FACS wash buffer, fixed with 1% paraformaldehyde for 20 min at room temperature, resuspended in PBS, and stored at 4°C, protected from light, until acquisition. All washing steps were performed at 700 x g for 3 min. Samples were acquired on a five-laser Cytek Aurora spectral flow cytometer (Cytek Biosciences) using SpectroFlo software v3.3.0. Spectral unmixing was performed using single-stained reference control cells and an unstained control acquired under identical instrument settings.

### Flow cytometry data processing

Flow cytometry data were processed using FlowJo software v10.10.1 (BD Biosciences). Sequential gating was performed to identify singlets, viable CD3^+^ T-cells, and CD4^+^ and CD8^+^ T-cell subsets following exclusion of CD14^+^ monocytes and CD19^+^ B cells. Memory^28^, helper^29^, regulatory^30^, circulating T follicular helper^31^, stem cell memory^32^, and the expression of activation, exhaustion, and degranulation markers were defined according to the phenotypic gating strategy shown in **Supplementary Fig. 1**.

SARS-CoV-2-specific T-cell responses were identified using the AIM assay^32^ according to the gating strategy shown in **Supplementary Fig. 2**. Antigen-specific conventional CD4^+^ T-cells were defined using a Boolean OR gate comprising CD69^+^OX40^+^, CD69^+^CD137^+^, and OX40^+^CD137^+^ cells, whereas antigen-specific CD8^+^ T-cells were identified as CD69^+^CD137^+^ cells. Antigen-specific Th17 cells were identified by CCR4^+^ CCR6^+^ co-expression, while Th1 and Th2 cells were defined as CCR4^−^ CXCR3^+^ and CCR4^+^ CXCR3^−^, respectively. Antigen-specific Tregs were identified using a Boolean gate defining GARP^+^ OX40^+^ CD137^+^ (triple-positive, Treg tri) cells or GARP^+^ CD137^+^ (double-positive, Treg bi) cells. Background activation measured in the corresponding unstimulated control (negative control) was subtracted from each antigen-stimulated condition. Responses yielding frequencies lower than those observed in the corresponding unstimulated control after background subtraction were considered negative and assigned a nominal value of 0.01% of the parental population for downstream analyses and graphical representation.

### Unsupervised spectral flow cytometry clustering

For the initial unsupervised spectral flow cytometry clustering, a subset of 45 participants from the LC cohort was selected to avoid potential bias associated with the unequal sample sizes between the RC (n = 45) and LC (n = 181) cohorts. Selection of participants was performed using propensity score matching to improve the comparability of demographic and clinical characteristics between LC and RC groups (**Supplementary Table 2**). Baseline characteristics of the RC and selected LC participants included in the unsupervised spectral flow cytometry clustering are summarized in **Supplementary Table 3**.

Unsupervised clustering was performed separately for the CD3^+^, CD4^+^, and CD8^+^ T-cell compartments in non-stimulated samples. To ensure equal contribution from each participant, 5,000 events were randomly sampled from each gated population. Consequently, each analysis included 225,000 events from the RC cohort (45 × 5,000 events) and 225,000 events from the LC cohort (45 × 5,000 events), resulting in a combined dataset of 450,000 events for unsupervised clustering.

The pooled dataset was used to generate Uniform Manifold Approximation and Projection (UMAP) embeddings followed by Flow Self-Organizing Map (FlowSOM) clustering to identify phenotypically distinct cell populations. The UMAP and FlowSOM algorithms were implemented using the corresponding plugins in FlowJo v10.10.1 (BD Biosciences, Ashland, OR, USA). The algorithms parameters were set to the default values of the respective FlowJo plugins. For each T-cell compartment, dimensionality reduction and clustering were performed using selected phenotypic and functional markers from the 26-marker spectral flow cytometry panel. The CD3^+^ analysis included CD25, LAG-3, GARP, CXCR5, CD69, OX40, TIM-3, CD137, CTLA-4, CXCR3, PD-1, CD45RA, ICOS, CD107a, CCR4, CCR6, CD27, CCR7, CD95/Fas, and CD127. The CD4^+^ analysis included CCR7, CD27, CD95/Fas, CD25, CD45RA, LAG-3, GARP, PD-1, CXCR5, CD137, TIM-3, CTLA-4, ICOS, CD127, CCR4, CD69, CD107a, CCR6, CXCR3, and OX40. The CD8^+^ analysis included LAG-3, CD25, PD-1, OX40, CD137, CTLA-4, ICOS, CD69, CD107a, TIM-3, CD127, CD45RA, CCR7, CD27, and CD95/Fas. Metaclusters were subsequently annotated post hoc based on their dominant marker expression patterns and mapped to established T-cell differentiation backbones and functional phenotypes according to current nomenclature guidelines, while explicitly accommodating activation-associated and transitional states^33^.

The R scripts generated by FlowJo were subsequently executed and adapted using R version 4.5.1 for downstream visualization, including UMAP representations, and dot plots summarizing marker expression across FlowSOM clusters.

### Cytokine concentrations

The concentrations of 30 cytokines in plasma and supernatants from in vitro PBMC stimulations were measured using the Cytokine Human Magnetic 30-Plex Panel from (Life Technologies), by the quantitative suspension array technology assays (xMAP, Luminex), according to the manufacturer’s instructions. The protocol was modified only by reducing the volume of samples, standards, and reagents by half, which did not compromise assay performance. Analytes in the panel included granulocyte colony-stimulating factor (G-CSF), granulocyte-macrophage colony-stimulating factor (GM-CSF), interferon (IFN)-α, IFN-γ, IL-1β, IL-1RA, IL-2, IL-2R, IL-4, IL-5, IL-6, IL-7, IL-8, IL-10, IL-12 (p40/p70), IL-13, IL-15, IL-17, tumor necrosis factor (TNF), eotaxin, IFN-γ-induced protein (IP-10), monocyte chemoattractant protein (MCP-1), monokine induced by IFN-γ (MIG), macrophage inflammatory protein (MIP)-1α, MIP-1β, RANTES (regulated on activation, normal T-cell expressed and secreted), epidermal growth factor (EGF), fibroblast growth factor (FGF), hepatocyte growth factor (HGF), and vascular endothelial growth factor (VEGF). LC and RC samples were balanced in each assay plate. The interpolation of concentrations was done using five-parameter logistic models using the XPONENT software. For plasma cytokines, values falling below the limit of detection were replaced with half the lower limit of quantification (LLOQ). For secreted cytokines in supernatants, values below LLOQ were replaced with half the LLOQ and values above the higher limit of quantification were not included in the analysis; the latter accounted for <5% of all measurements. Concentrations were reported as pg/mL and log_10_ transformed.

### SARS-CoV-2 serology

For LC participants, we measured IgG, IgA, and IgM levels (median fluorescence intensity, MFI) to the full-length (FL) SARS-CoV-2 nucleocapsid (N) and S antigens, the S subregions S1 and S2, and the receptor binding domain (RBD) from the Wuhan variant by quantitative suspension array technology assays (xMAP, Luminex), following a previously described protocol^34^ . Plasma samples were tested at a 1:500 dilution for the three isotypes. To quantify IgA, samples and controls were pretreated with anti-human IgG (Gullsorb) at 1:10 dilution, to avoid IgG interferences.

A nucleotide fragment encoding the ancestral N FL, followed by a 6xHis-tag, was cloned into pET22b expression vector, transformed in *E. coli* BL21 DE3, induced with IPTG, and purified by affinity chromatography using HisTrap columns, and controlled for purity by SDS-PAGE and Coomassie staining^35^ . The ancestral S and the RBD proteins were fused with C-terminal 6xHis and StrepTag sequences and purified from the supernatant of lentiviral-transduced CHO-S cells cultured under a fed-batch system^36^. Proteins were purified from culture supernatants by high-performance chromatography using the Ni Sepharose® Excel Resin (GE Healthcare), according to manufacturer’s instructions, dialyzed against PBS using Slide-A-Lyzer® dialysis cassettes (Thermo Fisher Scientific), quantified using NanoDrop TM One instrument (Thermo Fisher Scientific), and controlled for purity by SDS-PAGE using NuPAGE 3-12% Bis-tris gels (Life Technologies).

### Statistical analysis

To account for the compositional nature of flow cytometry frequency data, non-antigen specific canonical T-cell populations were arranged into a hierarchical structure reflecting the gating strategy and lineage relationships. Frequencies within each branch were transformed using centered log-ratio (CLR) transformations for nodes containing more than two components and log-ratio (LR) transformations for binary partitions. CD3^+^, CD4^+^, and CD8^+^ metacluster frequencies were CLR transformed. Frequencies of SARS-CoV-2-specific AIM^+^ T-cell populations were analyzed as the proportion of AIM^+^ cells within each parent subset and therefore did not constitute compositional data. These frequencies were logit transformed prior to statistical analyses.

Comparisons between LC and RC participants were performed using Wilcoxon rank-sum tests. Associations between LC status and T-cell frequencies were evaluated using multivariable logistic regression models, with LC status as the binary outcome, adjusted for age, sex, smoking status, comorbidities, and number of previous vaccine doses. Associations between clinical and demographic variables and transformed T-cell frequencies were assessed using multivariable linear regression models. Covariate adjustment sets were specified a priori according to the exposure of interest. Pairwise associations among T-cell populations were evaluated using Spearman correlation analyses. For analyses involving compositional T-cell subsets, only correlations between variables belonging to different compositional branches of the T-cell hierarchy were considered, to avoid spurious correlations induced by the compositional constraint. To visualize patterns of symptom co-occurrence across participants, a heatmap of binary symptom-presence data was generated. Hierarchical clustering of participants was performed using average linkage and Jaccard distances calculated from binary symptom-presence, while symptoms were clustered using average linkage and Euclidean distances.

Overall differences in CD3⁺ metacluster composition between LC and RC were assessed by PERMANOVA using Euclidean distances calculated from CLR-transformed metacluster frequencies (equivalent to Aitchison distances). Models included LC status, age, and sex, with marginal tests evaluated using 9999 permutations. Principal coordinate analysis (PCoA) was performed on the same distance matrices; the variance explained by each axis was calculated relative to the sum of positive eigenvalues. Homogeneity of multivariate dispersion between groups was assessed using the betadisper function followed by parametric ANOVA. To identify the metaclusters contributing most strongly to the LC association, the partial sum of squares attributable to LC status was estimated for each metacluster individually by comparing a reduced linear model including age and sex with a full model additionally including LC status.

To investigate coordinated associations among immune features and clinical manifestations, multilayer correlation networks were constructed using residualized variables. Separate networks were generated for non-antigen-specific T-cell populations, SARS-CoV-2-specific AIM^+^ T-cell populations, and T-cell metaclusters. For the AIM^+^ network, SARS-CoV-2 antibody measurements were included as an additional data layer. Continuous variables, including T-cell frequencies, cytokine concentrations, and antibody levels, were adjusted for age, sex, smoking status, comorbidities, and number of vaccine doses by extracting residuals from linear regression models. Binary symptom variables were adjusted for the same covariates using logistic regression and represented by deviance residuals.

Spearman correlations were calculated only between variables belonging to different data layers. For the non-antigen-specific T-cell and metacluster networks, evaluated edges included symptom-cytokine, symptom-T-cell, and cytokine-T-cell associations. For the AIM^+^ network, evaluated edges additionally included T-cell-antibody, symptom–antibody, and cytokine-antibody associations. Within-layer correlations were not included in any network.

To retain only robust associations, a bootstrap stability procedure was applied using 1000 iterations. In each bootstrap sample, covariate residualization and Spearman correlation estimation were repeated. Network edges were retained only if they met all of the following criteria: Spearman correlation coefficient ≥ 0.17 in the original dataset, sign stability ≥ 90% across bootstrap iterations, presence in at least 70% of bootstrap samples^37^ with |ρ| ≥ 0.15, and median absolute bootstrap correlation coefficient ≥ 0.15. Network analyses were performed either within participants with LC or by comparing participants reporting a given symptom with RC.

Differences in the coordination of SARS-CoV-2-specific T-cell responses between LC and RC were assessed using Spearman correlation matrices and linear regression models including interaction terms between LC status and the corresponding AIM^+^ T-cell frequency. The statistical significance of interaction terms was assessed using partial F-tests comparing nested linear regression models with and without the interaction term. For selected relationships, generalized additive models (GAMs) were used to visualize potentially non-linear associations. The definition of the thin-plate spline was based on the native robust algorithm from the mgcv R package. As a sensitivity analysis, multivariable regression models examining the association between T-cell subsets and LC status were repeated after restricting the analysis to participants with laboratory-confirmed SARS-CoV-2 infection.

Sample sizes for each analysis are indicated in the respective figure legends. All statistical tests were two-sided. P values < 0.05 were considered statistically significant. Given the exploratory nature of the analyses, no adjustment for multiple comparisons was applied; findings should therefore be interpreted as hypothesis-generating rather than confirmatory. Statistical analysis was performed in R version 4.2.2.

### Ethics approval and consent to participate

This study was approved by the IRB Comitè Ètic d′Investigació Clínica IDIAP Jordi Gol (code 21/100-PCV). Written informed consent was obtained from all participants prior to their participation in the study. Clinical trial number: not applicable.

## Results

Demographic and clinical characteristics of the study participants are summarized in Table 1. We analyzed PBMCs from individuals with LC (n = 181) and RC (n = 45), collected at a median of 595 days after the infection that led to LC onset, and 506 days after first SARS-CoV-2 infection, respectively. In addition to PBMC-based analyses, plasma antibody and soluble immune mediator measurements were available for participants with LC (**Fig. 1a**). Participants were predominantly female in both groups (82.3% in LC and 80.0% in RC), with median ages of 49.0 and 47.8 years, respectively (**Fig. 1b, c**), and similar in the presence of baseline comorbidities (41.4% in LC and 53.3% in RC) (**Table 1**). Although the difference did not reach statistical significance, a higher proportion of LC participants had a smoking history (44.8% of LC vs 28.9% of RC) (Table 1). Most participants had experienced a single documented SARS-CoV-2 infection and had received one or two vaccine doses by the time of sampling. Blood samples were obtained at a median of 595 days after initial symptom onset in the LC group and 506 days in RC (**Fig. 1d**). The groups also had similar median times since their most recent vaccination (145 versus 142 days) and most recent infection (519 versus 464 days) (Table 1). Overall, the groups were generally similar across the matching variables; however, despite the matching procedure, hospitalization during acute COVID-19 was more frequent among LC participants than RC (19.9% versus 2.2%; P = 0.004, **Fig. 1c)**.

**Figure 1.**
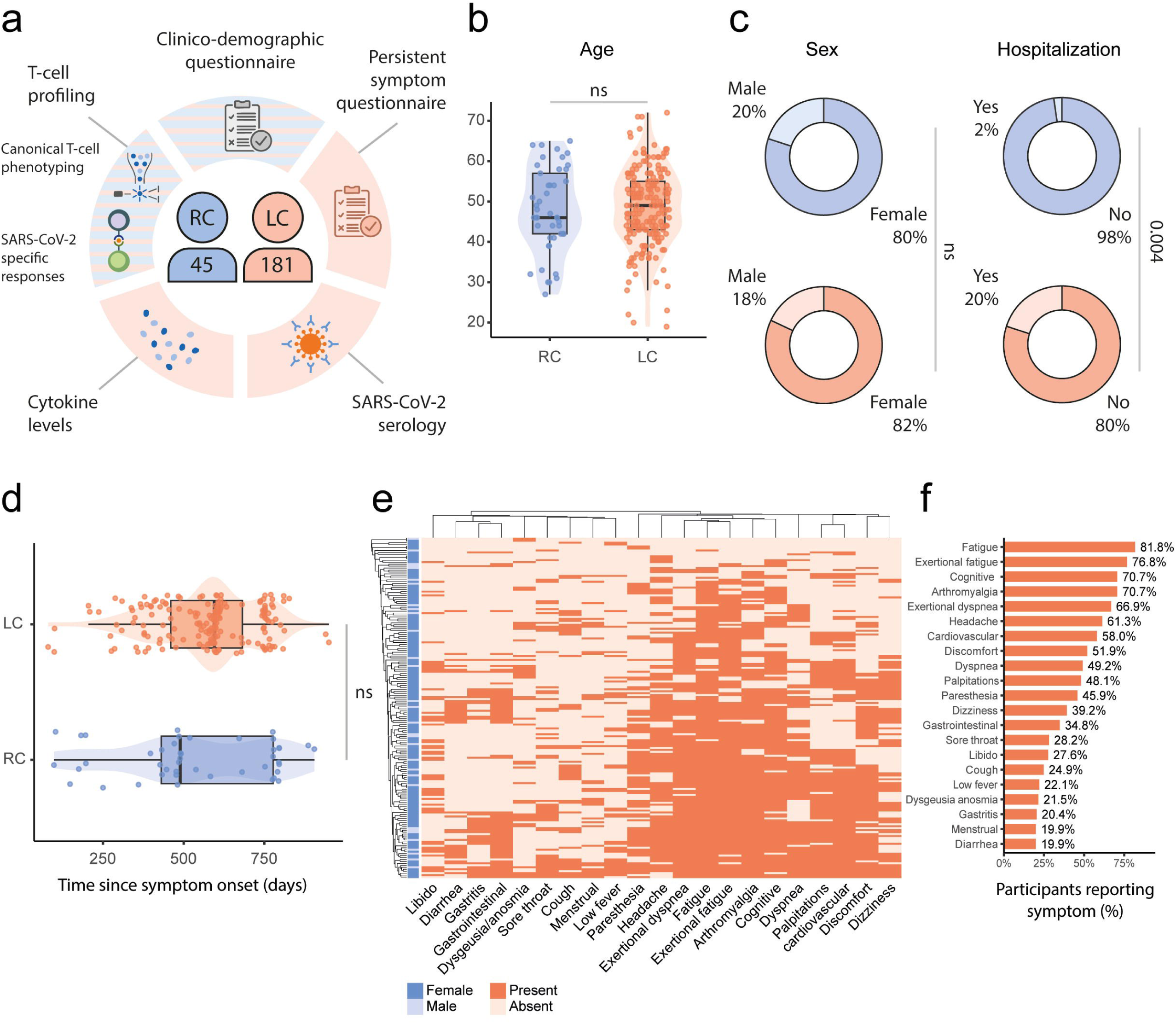
Study design and clinical characteristics of the study population. **a.** Overview of the study design and data collected. The study included 45 individuals who had recovered from COVID-19 (RC) and 181 individuals with Long COVID (LC). All participants completed a clinico-demographic questionnaire and underwent conventional and SARS-CoV-2-specific T-cell profiling. Participants with LC additionally completed a persistent-symptom questionnaire and were assessed for circulating cytokine levels and SARS-CoV-2 serology. **b.** Age distribution in the RC and LC groups. Groups were compared using Wilcoxon rank-sum test. **c.** Distribution of sex and hospitalization during acute COVID-19 in the RC and LC groups. Differences between groups were assessed using chi-squared tests. **d.** Time from initial symptom onset to sample collection in the RC and LC groups. Groups were compared using Wilcoxon rank-sum test. **e.** Heatmap showing the presence or absence of symptoms among participants with LC (n = 181). Rows represent participants and columns represent symptoms. Orange indicates symptom presence and pale orange indicates absence. Participants were hierarchically clustered using average linkage, and symptoms were clustered according to similarity in symptom co-occurrence. **f.** Prevalence of persistent symptoms among participants with LC. In b, and d, center lines indicate medians, boxes represent the interquartile range (IQR), and whiskers extend to 1.5 × IQR. P values are shown in the figure; ns, not significant; RC, recovered control; LC, Long COVID.

**Table 1.** Clinical and demographic characteristics of the Long COVID (n = 181) and recovered control cohorts (n = 45).

| Variable | Long COVID<br>(n = 181) | Recovered controls<br>(n = 45) | P-value |
|---|---|---|---|
| **Age**, median [IQR] | 49.0 [12] | 47.8 [10.5] | 0.38 |
| **Sex<sup>1</sup>** |  |  | 0.72 |
| Female | 149 (82.3%) | 36 (80.0%) |  |
| Male | 32 (17.7%) | 9 (20.0%) |  |
| **Baseline comorbidities<sup>a</sup>** |  |  | 0.15 |
| No | 106 (58.6%) | 21 (46.7%) |  |
| Yes | 75 (41.4%) | 24 (53.3%) |  |
| **Smoking status<sup>a</sup>** |  |  | 0.07 |
| Ever smoker | 81 (44.7%) | 13 (28.9%) |  |
| Non-smoker | 100 (55.3%) | 32 (71.1%) |  |
| **Hospitalization<sup>a</sup>** |  |  | 0.004 |
| No | 145 (80.1%) | 44 (97.8%) |  |
| Yes | 36 (19.9%) | 1 (2.2%) |  |
| **Number of vaccine doses<sup>a</sup>** |  |  | 0.16 |
| 0 | 21 (11.6%) | 10 (22.2%) |  |
| 1 | 51 (28.2%) | 14 (31.1%) |  |
| 2 | 93 (51.4%) | 16 (35.6%) |  |
| 3 | 16 (8.8%) | 5 (11.1%) |  |
| **Number of infections<sup>b</sup>** |  |  | 0.16 |
| 1 | 134 (74.0%) | 37 (82.2%) |  |
| 2 | 46 (25.4%) | 7 (15.6%) |  |
| 3 | 1 (0.6%) | 1 (2.2%) |  |
| Days since symptom onset, median [IQR] | 595.0 [222] | 506 [347] | 0.75 |
| Days since last vaccination, median [IQR] | 145.0 [113] | 142.0 [107.8] | 0.66 |
| Days since last infection, median [IQR] | 519.0 [316] | 464.0 [300] | 0.99 |

Data are presented as median [IQR] or n (%), as appropriate. Continuous variables were compared using the Wilcoxon rank-sum test, while categorical variables were compared using <sup>a</sup>Pearson’s chi-squared test or <sup>b</sup>Fisher’s test.

Clinical manifestations of LC were heterogeneous but displayed patterns of co-occurrence with a median of 10 symptoms per participant (**Fig. 1e**). Fatigue, exertional fatigue, arthromyalgia, cognitive symptoms, dyspnea, and exertional dyspnea were among the most prevalent manifestations (**Fig. 1f**) and frequently occurred together. Cardiovascular symptoms, palpitations, dizziness, and general discomfort also commonly co-occurred. Gastrointestinal (generic gastrointestinal symptoms, diarrhea, gastritis) and upper respiratory symptoms (cough, sore throat) were less prevalent and were frequently observed together within their respective domains. Dysgeusia/anosmia, menstrual symptoms, and low fever were among the least frequently reported manifestations.

Late post-acute Long COVID is associated with shifts in T-cell composition LC was associated with shifts in the peripheral T-cell landscape at a late time point after SARS-CoV-2 infection, we compared CLR-transformed frequencies of canonical CD4^+^ and CD8^+^ T-cell subsets (**Fig. 2a**) between individuals with LC and RC. LC cases showed higher total CD4^+^ T-cell frequencies and lower total CD8^+^ T-cell frequencies compared to RC (**Fig. 2b**, **Supplementary Fig. 3a**). The overall correlation structure among T-cell subsets was broadly conserved between groups (**Supplementary Fig. 4**). In both cohorts, naïve CD4^+^ and CD8^+^ populations correlated positively with one another and inversely with more differentiated CM, EM, and EMRA subsets, whereas corresponding memory populations across the CD4^+^ and CD8^+^ compartments were positively correlated.

**Figure 2.**
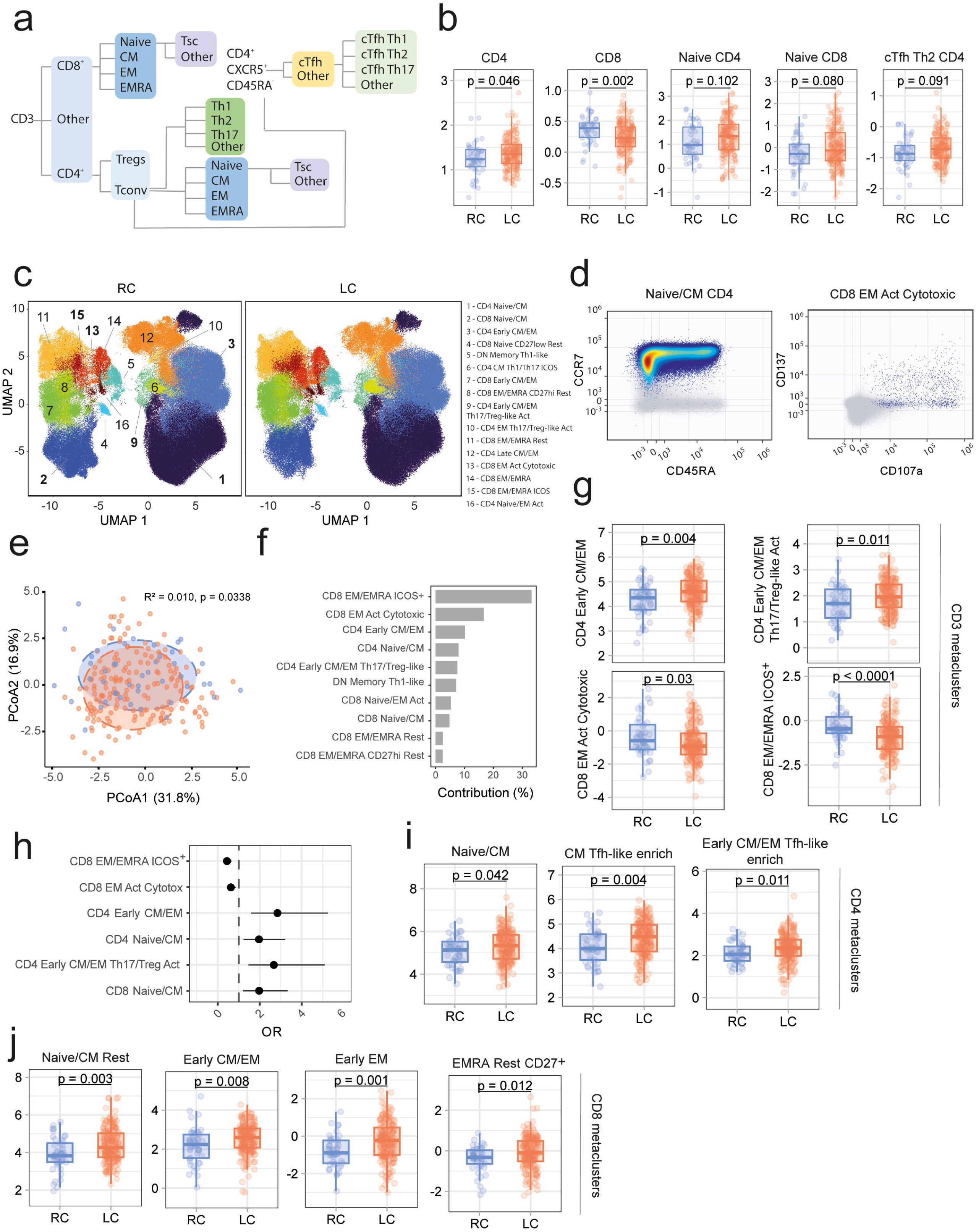
Altered conventional T-cell composition in participants with Long COVID. **a.** Hierarchical classification of canonical T-cell subsets used for compositional analysis. **b.** Comparison of CLR- or LR-transformed canonical T-cell subset frequencies between recovered controls (RC; blue) and participants with Long COVID (LC; orange). **c.** Uniform manifold approximation and projection (UMAP) visualization of CD3^+^ T-cell metaclusters in the RC and LC groups. Colors and numbers identify the 16 metaclusters. **d.** Representative biaxial flow-cytometry plots illustrating the phenotypic markers used to identify selected CD3^+^ T-cell metaclusters. **e.** Principal coordinate analysis (PCoA) of CD3^+^ T-cell subsets in the RC and LC groups. Points represent individual participants, and ellipses show the distribution of each group. The proportion of variance explained by each coordinate is indicated on the corresponding axis. The effect size (R²) and P value for LC status were estimated using permutational multivariate analysis of variance (PERMANOVA). **f.** Contribution of individual CD3^+^ T-cell metaclusters to the LC-associated sum of squares observed in the PERMANOVA. **g.** Comparison of CLR-transformed frequencies of selected CD3^+^ T-cell metaclusters between the RC and LC groups. **h.** Associations between CD3^+^ T-cell metacluster frequencies and LC status estimated using multivariable logistic regression (n = 225). Models were adjusted for age, sex, smoking status, comorbidities, and number of vaccine doses. Points represent odds ratios (ORs), and horizontal lines indicate 95% confidence intervals for a 1-unit increase in CLR-transformed frequency. The dashed line indicates OR = 1. **i.** Comparison of CLR-transformed frequencies of selected CD4^+^ T-cell metaclusters between the RC and LC groups. **j.** Comparison of CLR -transformed frequencies of selected CD8^+^ T-cell metaclusters between the RC and LC groups. In b, g, i, and j, center lines indicate medians, boxes represent the interquartile range (IQR), and whiskers extend to 1.5 × IQR. Two-sided P values were calculated using unpaired Wilcoxon rank-sum tests. CM, central memory; cTfh, circulating follicular helper T cells; EM, effector memory; EMRA, effector memory cells re-expressing CD45RA; Tconv, conventional T cells; Th, T helper; Tregs, regulatory T cells; Tsc, T stem cell memory; Act, activated; Rest, resting; PCoA, principal coordinate analysis; UMAP, uniform manifold approximation and projection.

In multivariable logistic regression models adjusting for confounder variables, LC was associated with a shift toward a naïve-skewed T-cell profile (**Supplementary Fig. 3b**). Higher proportions of CD4^+^ T-cells (OR = 5.02, 95% CI, 1.66-16.32), naïve CD4^+^ (OR = 1.62, 95% CI, 1.02-2.63) and CD8^+^ (OR = 1.80, 95% CI, 1.17-2.88), and cTfh Th2 (OR = 2.32, 95% CI, 1.06-5.30) cell subsets were associated with increased odds of LC, whereas total CD8^+^ T-cells were negatively associated with LC (OR = 0.14, 95% CI, 0.03-0.60).

To complement analyses of canonical T-cell subsets, we performed an unsupervised characterization of T-cell phenotypes to identify cellular populations that may not be captured by conventional gating strategies. We performed unsupervised analyses within the three major T-cell compartments (CD3^+^, CD4^+^ and CD8^+^). For each compartment, UMAP was used for dimensionality reduction and visualization, followed by FlowSOM clustering to identify phenotypically coherent metaclusters (**Fig. 2c**, **Supplementary Fig. 5**).

Unsupervised clustering of the CD3^+^ T-cell compartment resolved 16 metaclusters spanning naïve and CM populations, transitional CD4^+^ and CD8^+^ memory subsets, CD4^+^ Th1/Th17- and Treg-associated populations, activated and resting effector CD8^+^ populations, and a double-negative memory phenotype (**Fig. 2c, d, Supplementary Fig. 5**). Unsupervised clustering of the CD4^+^ and CD8^+^ T-cell compartments identified 15 and 14 metaclusters, respectively (**Supplementary Fig. 5**). The CD4^+^ compartment comprised naïve and CM populations, transitional and EM subsets, and Th1-, Th17- and Treg-associated populations. The CD8^+^ compartment included naïve and CM populations, transitional and EM subsets, and cytotoxic effector populations.

To assess whether the overall CD3⁺ metacluster composition differed according to LC status, we performed a PCoA followed by PERMANOVA (**Fig. 2e**). Although the groups showed substantial overlap in the PCoA, their global metacluster profiles differed significantly (PERMANOVA P = 0.0338), with LC status explaining 1.0% of the overall variation (R² = 0.01; **Fig. 2e**). This difference was not attributable to unequal within-group dispersion (PERMDISP ANOVA, P = 0.74). Decomposition of the LC-associated sum of squares indicated that CD8 EM/EMRA ICOS⁺ and CD8 EM activated cytotoxic cells were the largest contributors, accounting for approximately 33% and 17% of the LC-attributable variance, respectively. CD4 early CM/EM cells contributed further ∼10%, such that these three populations collectively accounted for ∼60% of the observed global compositional difference (**Fig. 2f**).

We next examined individual metaclusters to determine the direction of these differences and assess whether they persisted after covariate adjustment. Analysis of CD3⁺ metaclusters indicated a shift in LC towards naïve and early-memory phenotypes and away from cytotoxic effector populations (**Fig. 2g, Supplementary Fig. 3c**). In multivariable models, LC was associated with higher proportions of CD4 naïve/CM (OR = 1.96, 95% CI, 1.23-3.21), CD8 naïve/CM (OR = 1.95, 95% CI, 1.18-3.31), CD4 early CM/EM (OR = 2.84, 95% CI, 1.60-5.25), and CD4 early CM/EM Th17/Treg-like activated cells (OR = 2.67, 95% CI, 1.46-5.10) (**Fig. 2h, Supplementary Fig. 3d**). Conversely, higher proportions of CD8 cytotoxic EM (OR = 0.64, 95% CI, 0.47-0.87) and CD8 EM/EMRA ICOS⁺ cells (OR = 0.44, 95% CI, 0.28-0.66) were associated with lower odds of LC.

Separate analysis of the CD4⁺ compartment broadly supported the enrichment of naïve/CM and early-memory phenotypes observed among CD3⁺ metaclusters (**Fig. 2i, Supplementary Fig. 6a**). The CD4⁺-specific analysis additionally identified higher frequencies of CM Tfh-like enriched (adjusted OR = 2.41, 95% CI, 1.44-4.17) and early CM/EM Tfh-like enriched cells (adjusted OR = 1.82, 95% CI, 1.05-3.22) in LC (**Supplementary Fig. 6a**).

Similarly, the CD8⁺ analysis supported the relative enrichment of naïve/early-memory cells and depletion of activated cytotoxic effector populations (**Fig. 2j, Supplementary Fig. 6c**). Additional CD8⁺-specific associations included higher frequencies of EMRA resting CD27⁺ cells (adjusted OR = 1.97, 95% CI, 1.23-3.24) in LC (**Supplementary Fig. 6c**).

### LC is associated with changes in SARS-CoV-2–specific CD4^+^ and CD8^+^ AIM responses

We next quantified SARS-CoV-2-specific CD4+ and CD8+ T-cell responses to the S and MN antigens using AIM assays for total CD8⁺, total CD4⁺ T-cells and for Th1, Th2, Th17 and regulatory CD4⁺ subsets, defined according to established marker combinations (**Fig. 3a, Supplementary Fig. 2**). Positive SARS-CoV-2-specific CD4⁺ and CD8⁺ AIM responses were detected following stimulation with S and MN in both RC and LC (**Fig. 3b**).

**Figure 3.**
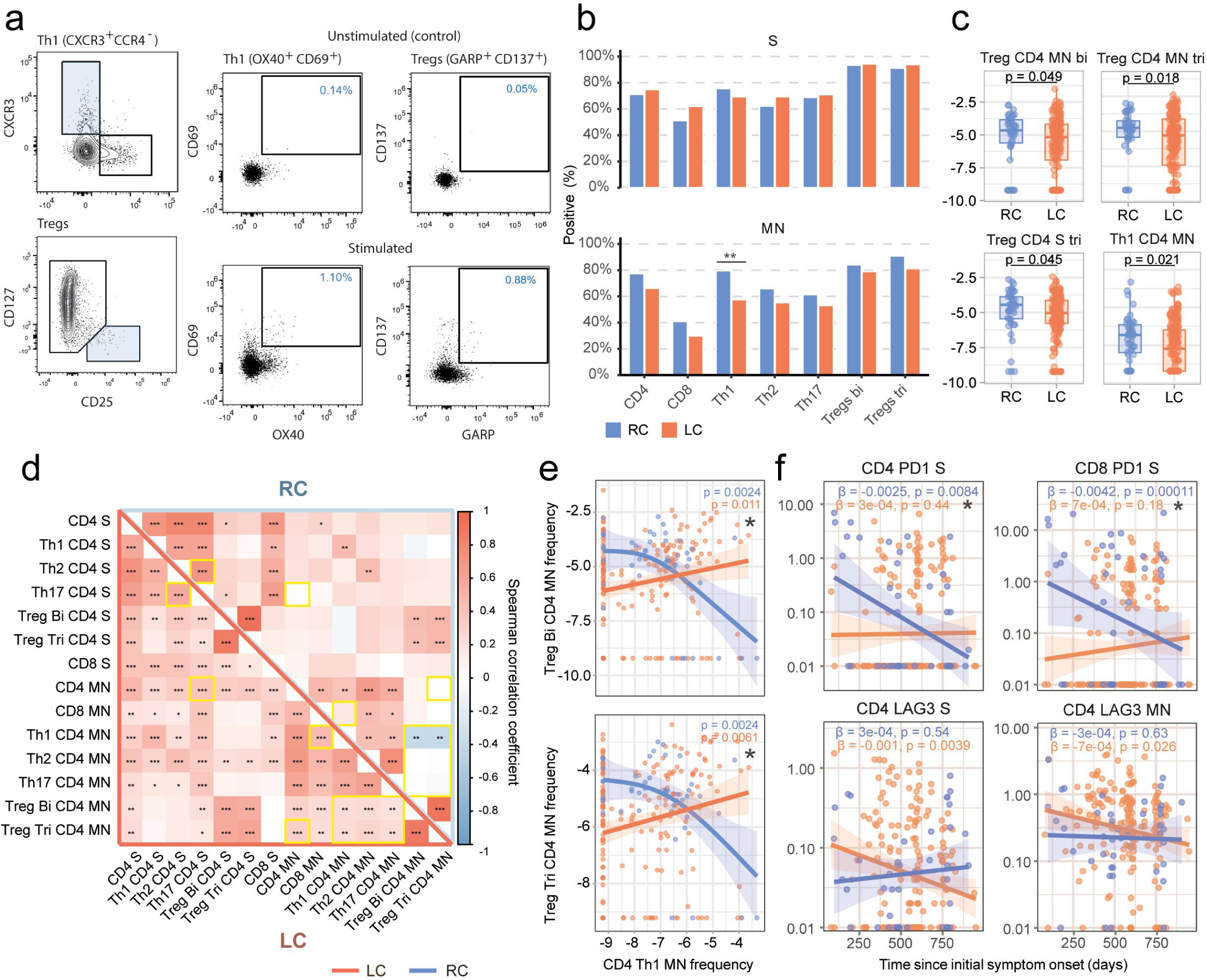
Long COVID is associated with altered coordination of SARS-CoV-2-specific T-cell responses. **a.** Representative flow-cytometry gating strategy used to identify SARS-CoV-2-specific activation-induced marker-positive (AIM^+^ ) CD4^+^ T-cell subsets, including Th1 cells and regulatory T cells (Tregs), following peptide stimulation. Percentages indicate the frequency of cells within the corresponding parent population. **b.** Percentage of participants with positive CD4^+^, CD8^+^, Th1, Th2, Th17, and Treg responses following stimulation with Spike (S) or combined membrane and nucleocapsid (MN) peptide pools. Differences in the proportions of positive responders between groups were assessed using two-sided Fisher’s exact tests. **c.** Comparison of logit-transformed frequencies of selected MN-specific AIM^+^ T-cell subsets between RC and LC participants. Center lines indicate medians, boxes represent the interquartile range (IQR), and whiskers extend to 1.5 × IQR. P values were calculated using unpaired Wilcoxon rank-sum tests. **d.** Spearman correlation matrices of logit-transformed frequencies of SARS-CoV-2-specific AIM^+^ CD4^+^ and CD8^+^ T-cell subsets following stimulation with S or MN peptide pools. Correlations are shown separately for RC participants in the upper triangle and LC participants in the lower triangle. Color intensity indicates the Spearman correlation coefficient (ρ). Asterisks within cells indicate significant correlations based on two-sided Spearman correlation tests. Yellow boxes highlight pairwise associations for which the relationship between AIM^+^ T-cell subsets differed significantly according to LC status, as assessed using linear regression models containing an interaction term between LC status and the corresponding AIM^+^ frequency. **e.** Generalized additive model (GAM)-fitted relationships between MN-specific CD4^+^ Th1 responses and bi-marker or tri-marker Treg responses in RC and LC participants. Curves were fitted separately for each group, and shaded areas indicate 95% confidence intervals. Reported P values indicate the significance of the group-specific smooth terms. An asterisk in the upper-right corner indicates a significant interaction between CD4^+^ Th1 MN frequency and LC status (*P* < 0.05). **f.** Associations between time since initial symptom onset and background-subtracted frequencies of CD4^+^ and CD8^+^ T cells expressing PD-1, TIM-3, or LAG-3 following stimulation with SARS-CoV-2 S or MN peptide pools. Frequencies were calculated within the respective total CD4^+^ or CD8^+^ T-cell population, and background subtraction was performed by subtracting the corresponding frequency in the unstimulated condition. Lines represent fitted linear regression models, and shaded areas indicate 95% confidence intervals. For LC participants, time since symptom onset was calculated from the SARS-CoV-2 infection associated with LC onset; for RC participants, it was calculated from the first documented SARS-CoV-2 infection. β coefficients and two-sided P values are shown separately for each group. An asterisk in the upper-right corner indicates a significant interaction between time since symptom onset and LC status (*P* < 0.05). Asterisks denote significance (\**P* < 0.05, \*\**P* < 0.01, and \*\*\**P* < 0.001). AIM, activation-induced marker; GAM, generalized additive model; LC, Long COVID; MN, membrane and nucleocapsid; RC, recovered control; S, Spike; Th, T helper; Treg, regulatory T cell; Treg bi, GARP^+^ CD137^+^ Tregs; Treg tri, GARP^+^ CD137^+^ OX40^+^ Tregs.

The proportion of responders ranged from 51-94% for S and 30-91% for MN depending on the T-cell subset. The proportion of responders was similar between groups across all T-cell subsets, except for MN-specific Th1 responses, which were more frequent in RC than in LC participants (**Fig. 3b**). As expected, S-specific responses were primarily associated with vaccination, whereas MN-specific responses correlated with the number of SARS-CoV-2 infections and time since symptom onset (**Supplementary Fig. 7**). We then investigated whether LC was associated with quantitative differences in SARS-CoV-2-specific T-cell responses. LC participants had lower frequencies of AIM+ Tregs upon S and MN stimulation as well as Th1 CD4⁺ T-cells upon MN stimulation (**Fig. 3c, Supplementary Fig. 8a**).

In multivariable regression analyses, AIM responses within Th1 CD4⁺ T-cells following MN stimulation (CD4⁺ Th1 MN) were significantly associated with lower odds of LC (OR = 0.84, 95% CI, 0.69-1.01) (**Supplementary Fig. 8b**). In addition, a MN-specific regulatory CD4⁺ compartment defined by the simultaneous expression of GARP, OX40 and CD137 (Treg CD4 MN Tri) showed a significant negative association with LC (OR = 0.78, 95% CI, 0.67-0.97).

### Altered coordination of SARS-CoV-2 specific T-cell responses in LC

AIM⁺ responses to S and MN antigens showed broadly positive correlations across T-cell subsets in both LC cases and RC, particularly among responses targeting the same antigen, including Th1, Th2, Th17, and Treg populations (**Fig. 3d**).

However, in the RC, Treg and Th1 MN responses were inversely associated, whereas this relationship showed a positive trend in LC cases (**Fig. 3e**). Multivariable linear regression models adjusted for age, sex, smoking, comorbidities, and number of vaccine doses confirmed that the association between Th1 and Treg MN responses differed according to LC status, as indicated by a significant interaction between Th1 responses and LC status (Treg bi (GARP^+^ CD137^+^): p = 7.9 × 10⁻ ; Treg Tri (GARP^+^ OX40^+^ CD137^+^): p = 5.9 × 10⁻^3^).

This was suggestive of an altered coordination, which also extended to MN-induced cytokine secretion. In RC, MN AIM^+^ Th1 cells were inversely associated with IFN-γ and IL-12/IL-23 secretion, whereas both relationships were positive in LC cases (**Supplementary Fig. 9**). The differences between groups were supported by significant interactions between MN AIM^+^ Th1 responses and LC status for IFN-γ (P = 6.0 × 10⁻ ) and IL-12/IL-23p40 (P = 0.003). Together, these findings suggest altered coordination among regulatory and effector CD4+ T-cells and cytokine responses in LC.

### Kinetics of T-cell frequencies expressing exhaustion markers upon stimulation differ between LC and RC

Since LC has been associated with exhausted T-cells/markers, we explored if there were differences in frequencies of AIM^+^ T-cells expressing exhaustion markers (PD-1 or LAG-3) after S or MN stimulation between LC and RC. No significant differences were detected, nevertheless, among RC, longer time since initial symptom onset was associated with lower frequencies of PD-1⁺ CD4⁺ and CD8⁺ T-cells after S stimulation, whereas no corresponding association was observed in participants with LC, resulting in significant interactions between time and LC status. This pattern was consistent with a stronger early PD-1⁺ response in RC compared to LC followed by contraction (**Fig. 3f**). Conversely, among participants with LC, longer time since initial symptom onset was significantly associated with lower frequencies of LAG-3⁺ CD4⁺ T-cells after S or MN stimulation, whereas no significant associations with time since symptom onset were observed in RC.

### Persistent symptoms are associated with global and specific patterns of T-cell alterations

We next examined whether the canonical and metacluster-defined T-cell populations associated with LC were part of coordinated immune programs linked to circulating cytokines, and clinical manifestations in LC. We performed two complementary network analyses. First, we constructed symptom-specific networks comparing individuals with LC reporting each symptom with RC, thereby identifying T-cell populations that differed between each symptomatic LC subgroup and RC. Second, we constructed a multilayer correlation network integrating T-cell populations, cytokines, antibody responses and symptom variables using data from individuals with LC. Because cytokine measurements and reported symptoms were not available for RC, this analysis was restricted to the LC cohort and enabled the identification of T-cell populations associated with particular symptoms among participants with LC. Together, these approaches allowed us to distinguish T-cell alterations associated with specific symptoms from broader LC-associated alterations, and to identify symptoms for which these broader alterations were particularly pronounced.

Across the network, several conventional T-cell populations exhibited broad associations with LC symptoms (**Fig. 4a, b**) consistent with previous analyses, whereas stronger associations with individual symptoms were observed for selected subsets. Overall, symptomatic LC was characterized by a shift towards greater CD4⁺ and naïve T-cell representation, accompanied by lower frequencies of more differentiated EM/EMRA CD8⁺, Tsc CD4⁺, and total CD8⁺ T-cells (**Fig. 4a, b**). Total CD4⁺ T-cells showed the broadest positive associations across symptoms, followed by naïve CD4⁺ and CD8⁺ T-cells. More restricted positive associations were observed for cTfh Th2 cells, particularly with gastritis and cough. Total CD8⁺ T-cell frequencies were lower among individuals with several symptoms compared with RC, consistent with the overall reduction in CD8⁺ T-cell representation in LC. Within the LC cohort, however, higher total CD8⁺ T-cells were associated with discomfort, exertional dyspnoea, cardiovascular symptoms, arthromyalgia, fatigue, and palpitations, suggesting within group variation differed from the overall LC -RC contrast. Moreover, naïve CD4⁺ T-cell frequencies were positively associated with cough within the LC cohort, indicating that the broader increase in this subset was particularly pronounced among participants reporting cough.

**Figure 4.**
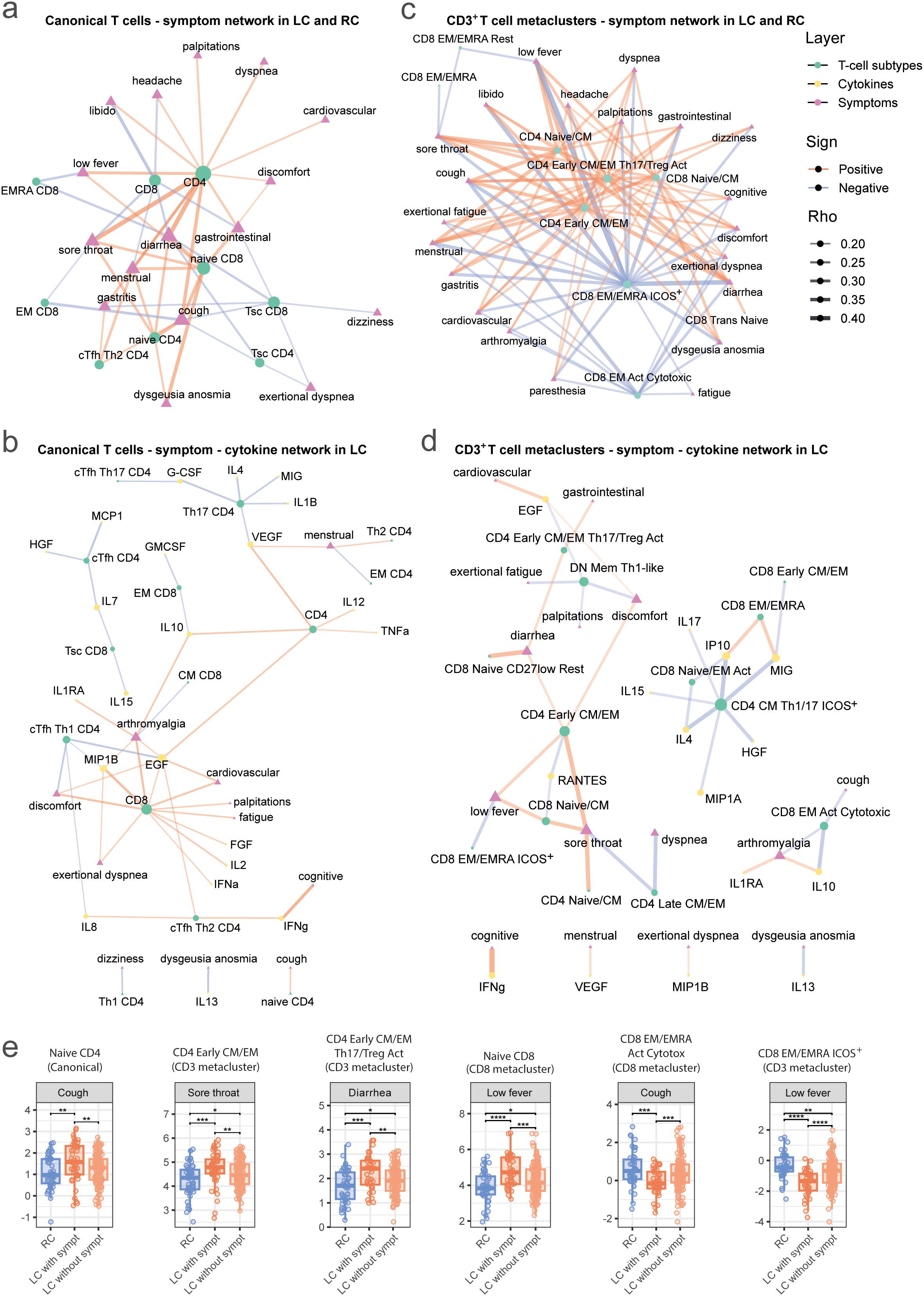
Alterations in unspecific and CD3^+^ T-cell subsets, and their associations with cytokines and symptoms in Long COVID. **a, b.** Residualized multilayer correlation networks integrating symptoms with canonical T-cell subsets (a) or CD3^+^ T-cell metaclusters (b) across recovered controls and participants with Long COVID (n = 225). Symptom nodes represent the presence or absence of individual Long COVID symptoms. Continuous and binary variables were adjusted for age, sex, smoking status, comorbidities, and number of vaccine doses using linear regression or logistic regression, respectively. Edges represent Spearman correlations between residuals from different data layers and were retained after bootstrap-based stability filtering (B = 200). **c, d.** Residualized multilayer correlation networks integrating symptoms, cytokines, and canonical T-cell subsets (c) or CD3^+^ T-cell metaclusters (d) among participants with Long COVID (n = 140). Symptom nodes represent the presence or absence of individual Long COVID symptoms. Covariate adjustment and correlation and stability analyses were performed as described for (a, b). **e.** Frequencies of selected canonical T-cell subsets and CD3^+^ or CD8^+^ T-cell metaclusters in recovered controls (RC), participants with Long COVID reporting the indicated symptom, and participants with Long COVID not reporting that symptom. Points represent individual participants, center lines indicate medians, boxes represent the interquartile range (IQR), and whiskers extend to 1.5 × IQR. Asterisks denote significance (\**P* < 0.05, \*\**P* < 0.01, \*\*\**P* < 0.001; Wilcoxon rank-sum tests). In (a–d), node colors indicate data layers: T-cell subsets (green), cytokines (yellow), and symptoms (pink). Edge colors indicate positive (orange) or negative (blue) associations, and edge widths are proportional to the median bootstrap Spearman correlation coefficient (ρ). CM, central memory; cTfh, circulating follicular helper T cells; EM, effector memory; EMRA, effector memory cells re-expressing CD45RA; LC, Long COVID; RC, recovered control; Th, T helper; Tconv, conventional T cells; Tregs, regulatory T cells; Tsc, T stem cell memory.

Analysis of the T-cell metaclusters revealed similar but more detailed patterns. Overall, LC was broadly characterized by increased frequencies of naïve and early-memory T-cell phenotypes (**Fig. 4c, Supplementary Fig. 10a, b**). Within the LC cohort, selected naïve and early-memory populations were more frequent among participants reporting sore throat, cough, or low fever than among those without these symptoms, suggesting that their broader LC-associated increases were especially marked in relation to these symptoms, although the specific associations varied across metaclusters (**Fig. 4d, e), Supplementary Fig. 10c, d**). Conversely, LC was broadly characterized by lower frequencies of activated or cytotoxic EM/EMRA populations (**Fig. 4c, Supplementary Fig. 10a, b**). Similarly, selected EM/EMRA populations were less frequent among LC participants reporting low fever, cough, sore throat, diarrhea, or arthritis than among those without these symptoms, suggesting that their broader LC-associated reductions were accentuated among participants experiencing these manifestations. (**New Fig. 4d, e), Supplementary Fig. 10c, d**). An exception to this general pattern was the CD27⁺ resting EMRA CD8 population, which showed positive associations with LC and with multiple symptoms (**Supplementary Fig. 10b, d**). CD4 and CD8 CD27_low_ naïve-like populations showed a distinct pattern from conventional naïve populations, with symptom-specific negative associations rather than the broad positive associations observed for the wider naïve/early-memory compartment (**Supplementary Fig. 10**). Several more differentiated or activated populations also showed more restricted negative symptom associations, including CD4 CM ICOS^+^ enriched and activated CM Treg-like populations (**Supplementary Fig. 10a**), CD8 late CM/EM cells, and ICOS^+^ EMRA populations (**Supplementary Fig. 10b**).

Together, these findings indicate that persistent symptoms are associated with broad shifts toward naïve and early-memory T-cell phenotypes and away from more differentiated populations, with some subsets showing more pronounced alterations in relation to particular symptoms and others displaying more restricted symptom-specific associations.

### Different cytokine environments are associated with altered T-cell subsets and specific symptoms

Since T-cell differentiation and function are closely shaped by the surrounding cytokine environment, we examined whether the cellular patterns were accompanied by symptom-associated changes in soluble immune mediators (**Fig. 4b, d, Supplementary Fig. 10c, d, Supplementary Fig. 11**). Arthromyalgia was associated with elevated concentrations of immunoregulatory (IL-10, IL-1RA) mediators. In addition, cardiovascular symptoms and general discomfort were both associated with higher EGF levels. Dysgeusia/anosmia was associated with lower IL-13 levels, whereas cognitive symptoms were more frequent in individuals with higher circulating IFN-γ levels. Exertional dyspnea was associated with higher MIP-1β levels, and menstrual symptoms were associated with higher VEGF concentrations.

We next focused on associations involving T-cell populations, cytokines, and symptoms to identify coordinated immune patterns (**Fig. 4a, c, Supplementary Fig. 10c, d**). Exertional dyspnea was positively associated with MIP-1β and total CD8⁺ T-cells, with CD8⁺ T-cells also associated with this symptom. Arthromyalgia was additionally positively associated with IL-10 and negatively associated with activated cytotoxic EM CD8⁺ T-cells, which were themselves negatively correlated with IL-10. Similarly, cardiovascular symptoms and discomfort were positively associated with both EGF and CD8⁺ T-cells, while EGF concentrations were positively correlated with CD8⁺ T-cells. In contrast, cTfh Th1 CD4⁺ cells were negatively associated with both discomfort and EGF.

These results identify several symptom-associated cytokine environments that are associated with alterations in particular T-cell populations.

### Antigen-specific T-cell responses are associated with clinical symptoms and humoral responses

We next extended the network analyses to antigen-specific AIM⁺ T-cell responses. In the analyses comparing symptom-positive individuals with LC to RC, AIM⁺ CD4⁺ Treg responses to both S and MN antigens showed consistent negative associations with multiple symptoms (**Fig. 5a**). AIM⁺ total CD4⁺, and Th1 CD4⁺responses to MN also showed more restricted negative associations with diarrhea, and headache, respectively. Within the LC multilayer network, we integrated AIM⁺ T-cell responses, cytokines, clinical variables, and additionally SARS-CoV-2 serology. AIM⁺ total CD8⁺, total CD4⁺, and Th17 CD4⁺ responses to S were positively associated with cardiovascular symptoms and palpitations, while Th2 CD4⁺ responses to S were positively associated with paresthesia (**Fig. 5b**).

**Figure 5.**
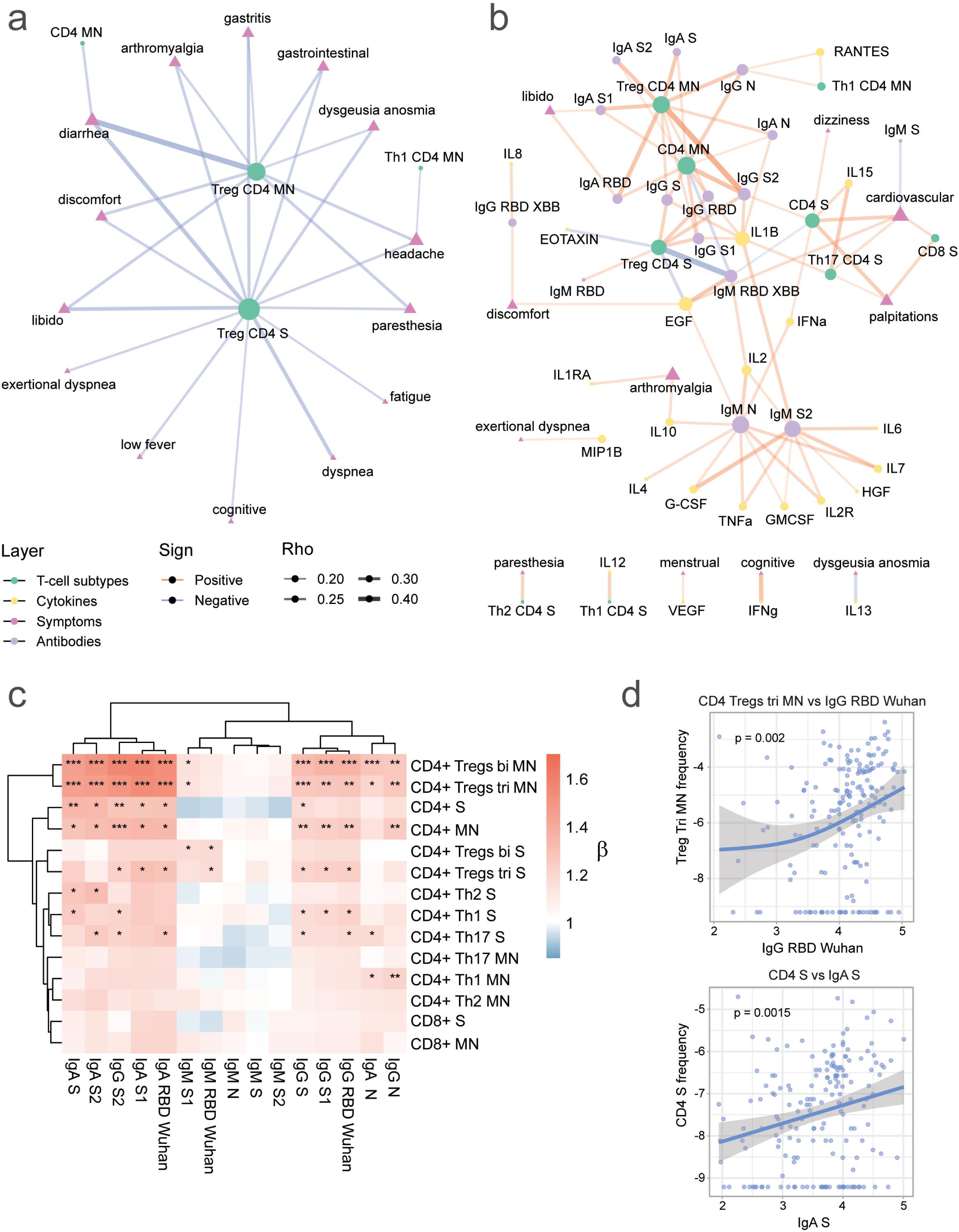
**a.** Residualized multilayer correlation networks integrating symptoms with AIM^+^ T-cell subsets across recovered controls and participants with Long COVID (n = 225). Symptom nodes represent the presence or absence of individual Long COVID symptoms. Continuous and binary variables were adjusted for age, sex, smoking status, comorbidities, and number of vaccine doses using linear regression or logistic regression, respectively. Edges represent Spearman correlations between residuals from different data layers and were retained after bootstrap-based stability filtering (B = 200). **b.** Residualized multilayer correlation networks integrating symptoms, cytokines, antibody levels, and AIM^+^ T-cell subsets among participants with Long COVID (n = 140). Symptom nodes represent the presence or absence of individual Long COVID symptoms. Covariate adjustment and correlation and stability analyses were performed as described for (a). **c.** Spearman correlation matrices of logit-transformed frequencies of SARS-CoV-2-specific (AIM^+^) CD4^+^ and CD8^+^ T-cell subsets following stimulation with Spike (S) or membrane/nucleocapsid (MN) peptide pools among LC. Color intensity indicates the Spearman correlation coefficient (ρ). Asterisks denote significance (\**P* < 0.05, \*\**P* < 0.01, \*\*\**P* < 0.001; two-sided Spearman correlation test). **d**. Generalized additive model (GAM)-fitted relationships between MN-specific CD4^+^ Th1 and Treg responses in RC (blue) and LC participants (red). Curves and 95% confidence intervals were fitted separately for each group. Reported P values indicate the significance of the group-specific smooth term. Yellow boxes highlight pairwise associations for which the relationship between AIM^+^ T-cell subsets differed significantly by Long COVID status, as assessed by linear regression models including an interaction term between Long COVID status and the corresponding AIM^+^ frequency. An asterisk in the upper-right corner indicates a significant interaction between CD4 Th1 MN frequency and Long COVID status (*P* < 0.05). In (a, b), node colors indicate data layers: T-cell subsets (green), cytokines (yellow), and symptoms (pink). Edge colors indicate positive (orange) or negative (blue) associations, and edge widths are proportional to the median bootstrap Spearman correlation coefficient (ρ). AIM, activation-induced marker; LC, Long COVID; MN, membrane and nucleocapsid; RC, recovered control; S, Spike; Th, T helper; Treg, regulatory T cell; Treg bi, GARP^+^ CD137^+^ Tregs; Treg tri, GARP^+^ CD137^+^ OX40^+^ Tregs.

Antigen-specific cellular responses were also closely related to the antibody response. Within the LC cohort, SARS-CoV-2 antibody levels were generally positively correlated with AIM⁺ CD4⁺ T-cell responses (**Fig. 5c, d**). MN-specific Treg and total CD4⁺ responses showed the strongest and broadest associations, correlating with multiple IgA and IgG responses against both S and N antigens. Similar patterns were found for S-specific Treg and total CD4⁺ responses. Similarly, MN-specific Th1 responses correlated with N-specific IgG and IgA levels, whereas S-specific Th1 responses correlated with several S-specific IgG and IgA measurements.

Collectively, antigen-specific T-cell responses showed distinct associations with clinical symptoms, Treg responses were broadly negatively associated with several symptoms, whereas other subsets showed more restricted symptom-specific patterns. In addition, the positive correlations between T-cell responses and SARS-CoV-2 antibody levels indicated a close coordination between cellular and humoral immunity.

## Discussion

In this study, LC was associated with a broad reorganization of the peripheral T-cell compartment, and altered coordination of SARS-CoV-2-specific T-cell responses. LC was characterized by a shift towards naïve and early-memory phenotypes, accompanied by lower representation of activated and/or cytotoxic EM and EMRA populations.

Symptom analyses reflected this shared background but suggested that selected alterations were accentuated in particular clinical groups. Naïve and early-memory frequencies were most consistently increased among participants reporting sore throat, cough or low fever, whereas reductions in activated and/or cytotoxic EM and EMRA populations extended across a broader group of symptoms. Notably, CD27 expression further refined this pattern. Within the EMRA compartment, the relatively less differentiated CD27⁺ resting CD8 EMRA population was increased in LC and several symptom groups, whereas the more differentiated CD4 and CD8 CD27_low_ resting naïve/CM populations were lower in LC participants with gastritis than in RC.

Circulating T-cell frequencies cannot distinguish between altered survival, proliferation and trafficking, therefore, the apparent depletion of activated or cytotoxic effector-memory cells from blood could indicate impaired generation or maintenance of these populations, but it could equally reflect preferential recruitment to inflamed tissues. Effector and antigen-experienced T-cells are intrinsically more capable than naïve cells of trafficking to inflammatory sites^38^, and tissue-based imaging has demonstrated persistent T-cell activation in organs including the gut and lungs after SARS-CoV-2 infection^39^. Thus, the relative enrichment of naïve/early-memory cells in blood might be due to differentiated cells leaving the circulation. If the pattern found in blood reflects the state in the tissues, it could indicate impaired maturation from early-memory into functional effector states, or increased loss of differentiated cells. The blood phenotype therefore supports persistent immune reorganization but does not establish whether in LC effector activity is decreased systemically or concentrated in tissues.

Evidence from previous studies points in different directions regarding T-cell composition in LC. Consistent with our findings, increased frequencies of immature or naïve CD4⁺ and CD8⁺ T-cells, together with reductions in activated or cytotoxic effector-memory populations, have been reported in adult LC cohorts^4,19^, while paediatric LC has been associated with a higher CD4⁺ and lower CD8⁺ representation relative to recovered controls^40^. Increased CD4⁺ Tfh and CM frequencies have also been previously described in LC^8^. Conversely, other studies have reported incomplete restoration of naïve CD4⁺ and CD8⁺ populations^20^, higher effector and lower CM CD4⁺ frequencies in LC with fatigue^24^, increased CD8⁺ TEMRA cells^21,23^, and sustained effector-biased SARS-CoV-2-specific CD8⁺ responses^21^. These apparent discrepancies may reflect differences in follow-up time, acute disease severity, symptom composition, phenotypic definitions, and antigen specificity. They may also arise from the use of different denominators or readouts, as frequencies among PBMCs, proportions within CD4⁺ or CD8⁺ parental populations, and absolute cell counts are not directly comparable. Indeed, our opposing findings for resting and activated EMRA subsets illustrate how broad phenotypic classifications may conceal distinct population-specific alterations.

LC was also characterized by altered coordination of MN-specific AIM⁺ Treg and Th1 responses. Their inverse relationship in RC may reflect successful control of effector activity and inflammatory responses, resolved infection-derived antigen stimulation, or opposed regulatory and Th1 effector programs. In LC, regulatory and effector responses tended to increase together, potentially indicating compensatory Treg activation during persistent Th1 stimulation, maintenance of both populations by residual antigen, or ineffective suppression of effector responses despite Treg activation.

This altered coordination was observed alongside the lower odds of LC associated with stronger MN-specific Th1 and Treg responses and the negative associations of Treg frequencies with several symptoms. Together, these findings could support two non-mutually exclusive interpretations. If circulating frequencies reflect tissue composition, LC may involve insufficient generation or maintenance of MN-specific effector responses to control persistent antigen presence, accompanied by a compensatory but potentially inadequate regulatory response. Alternatively, if lower circulating frequencies reflect tissue redistribution, both effector and regulatory populations may be preferentially recruited to sites of persistent antigen or inflammation. Their positive association in LC could then reflect coordinated mobilization of these responses. Functional suppression assays would be required to establish whether the AIM⁺ Tregs identified in LC have an altered regulatory capacity. The restriction of this altered coordination to MN may also be relevant because M and N responses derive from infection, whereas S-specific memory reflects the combined effects of infection and vaccination. Vaccine-induced expansion and reshaping of S-specific T-cell populations may therefore weaken or obscure the relationship between regulatory and Th1 responses established following infection.

In contrast to our findings, a previous study reported increased CD4⁺ Th1 responses to both S and N approximately one year after infection in individuals with LC^41^. However, the study’s limited sample size (21 participants) may have contributed to the discrepant results. In addition, SARS-CoV-2-specific Treg frequencies did not differ between LC and recovered individuals in another study using combined S and broader T-scan peptide stimulation^8^.

Within LC, antibody levels were positively correlated with several AIM⁺ CD4⁺ responses, indicating at least partial cellular-humoral coordination. The broadest associations involved MN-specific Treg and total CD4⁺ responses, which correlated with multiple IgA and IgG measurements against S and N. This contrasts with the lack of association between total SARS-CoV-2-specific T-cells and anti-RBD antibodies reported^7^, although differences in time since LC onset or SARS-CoV-2 antigens used for stimulation may have contributed to this discrepancy.

The distinct relationships between time since initial symptom onset and PD-1⁺ CD4⁺ and CD8⁺ T-cell frequencies after S-stimulation in LC and RC suggest that antigen-specific T-cell activation resolves differently following recovery and in LC. In RC, higher frequencies closer to symptom onset followed by a decline are consistent with contraction of an initially activated response. The absence of a comparable decline in LC, together with the lack of higher frequencies closer to symptom onset could indicate an impaired initial response to SARS-CoV-2 antigens.

The network analysis identified interconnected cellular and soluble immune patterns associated with particular LC symptoms. The associations of MIP-1β and circulating CD8⁺ T-cells with exertional dyspnoea may reflect a systemic CD8-linked inflammatory state. MIP-1β/CCL4 is produced by activated cytotoxic lymphocytes and other immune populations and contributes to immune-cell recruitment, although measurements in peripheral blood and plasma cannot establish its cellular source or indicate whether the corresponding interactions occur within affected tissues. Notably, altered circulating CCL4 has also been reported in LC, and CCL4 has emerged within inflammatory plasma-protein networks associated with breathlessness, supporting a potential role for this chemokine in persistent inflammatory manifestations of the disease^22,42^. Arthromyalgia was additionally associated with higher IL-10 and lower frequencies of activated cytotoxic EM CD8⁺ cells, while these two immune measurements were inversely correlated. This pattern is compatible with a compensatory regulatory response accompanying reduced circulating cytotoxic activation. Previous studies of circulating IL-10 in LC have reported lower levels in LC than in recovered individuals, suggesting that our symptom-specific association may reflect regulatory heterogeneity within LC rather than a generalized increase in IL-10^43,44^. Higher IFN-γ has also been associated with impairments in cognitive functions after viral infections^45^. In addition, EGF and total CD8⁺ T-cells covaried with cardiovascular symptoms and discomfort, potentially linking cellular alterations with tissue-injury or repair processes. Consistent with this possibility, changes in circulating EGF have also been associated with post-acute symptom trajectories^46^, while broader proteomic studies of LC have identified persistent alterations in vascular and tissue-remodelling pathways^47,48^.

Our study has several limitations. First, cytokine and antibody data were available only for LC. Second, hospitalization was more frequent in LC than RC, and thus residual confounding by acute severity cannot be excluded, although the number of hospitalized individuals was low. Third, measurements in peripheral blood do not fully represent tissue-resident or tissue-mobilized populations. Fourth, the cross-sectional design precludes assessment of within-individual longitudinal changes. Finally, given the large number of symptom–immune mediator comparisons and the absence of adjustment for multiple testing, these analyses should be considered exploratory and may include false-positive associations. The findings should therefore be regarded as hypothesis-generating and require independent validation before being interpreted as symptom-specific biomarkers or evidence of causal relationships.

Overall, our findings support an unresolved immune response in LC, characterized by a broad reorganization of circulating T-cells towards naïve and early-memory phenotypes at the expense of activated and cytotoxic EM and EMRA populations, together with altered coordination of SARS-CoV-2-specific regulatory and effector responses. These alterations were further linked to soluble immune mediators and heterogeneous clinical manifestations. These findings refine our understanding of immune dysregulation in LC and may provide a basis for identifying candidate biomarkers and highlights pathways that warrant further investigation as potential targets for therapeutic intervention.

## Data Availability

Anonymized data produced in the present study are available upon reasonable request to the authors

## Declaration of generative AI and AI-assisted technologies in the manuscript preparation process

During the preparation of this work, the authors ChatGPT by Open AI to improve the language readability. After using this tool/service, the authors reviewed and edited the content as needed and takes full responsibility for the content of the published article.

## Acknowledgements

We would like to express our gratitude to the participants of this study for their time and involvement despite the challenges associated with their condition, as well as the “Col·lectiu d’afectades i afectats persistents per la COVID-19” and in particular Silvia Soler for their support and valuable contributions. We also thank Eduard Velasco at IDIAPJG for the administrative assistance and the nursing team for their help with sample collection in the CovidCatCentral Cohort. We thank Selena Alonso, Luis Molinos-Albert and Robert Mitchell at ISGlobal for laboratory assistance. We also thank the the Cytometry Platform of the Institut de Investigacions Biomèdiques August Pi I Sunyer (IDIBAPS), and the ISGlobal Immune Response and Biomarkers Core Facility for technical support.

## Contributions

G.M. A.B., D.P. and C.D. designed the cohort study. A.B., D.P., D.M., A.A., A.R-C., A.R-M., J.V-A., R.A., G.M. recruited participants and collected data. G.K., D.B., C.T., S.C. developed the assays, processed the samples, performed the assays and data preprocessing. C.D., G.M. and R.A. contributed with key reagents and expertise. B.S., R.S. and O.R. performed data management and curation. C.M.P. and G.K. analyzed the data. G.M. and C.D. supervised the assays and data analyses. C.M.P., G.K. and G.M. wrote the first draft of the manuscript. All authors reviewed and approved the final version as submitted to the journal.

## Data and code availability

De-identified data as well as datasets and code to generate all manuscript figures will be deposited at CORA repository. The raw identifying data are protected and are not available due to data privacy laws.

## References

1. Post COVID-19 condition (long COVID). https://www.who.int/news-room/fact-sheets/detail/post-covid-19-condition-(long-covid).

2. Altmann, D. M., Whettlock, E. M., Liu, S., Arachchillage, D. J. & Boyton, R. J. The immunology of long COVID. Nature Reviews Immunology 2023 23:10 23, 618–634 (2023).

3. Swank, Z. et al. Persistent Circulating Severe Acute Respiratory Syndrome Coronavirus 2 Spike Is Associated With Post-acute Coronavirus Disease 2019 Sequelae. Clinical Infectious Diseases 76, e487–e490 (2023).

4. Springe, M. L. et al. Immune dysregulation in prolonged Long-COVID: lymphocytes emerge as key mediators of persistent inflammation, exhaustion and cytotoxicity. Journal of Translational Medicine 2026 24:1 24, 527-(2026).

5. Guerrera, G. et al. Identification of an immunological signature of long COVID syndrome. Front. Immunol. 15, 1502937 (2024).

6. Ober, V. et al. Systemic and SARS-CoV-2 specific Immune Disturbances in Individuals With Post–COVID Syndrome. J. Infect. Dis. 232, 50–59 (2025).

7. Aid, M. et al. Long COVID involves activation of proinflammatory and immune exhaustion pathways. Nature Immunology 2025 27:1 27, 61–71 (2025).

8. Yin, K. et al. Long COVID manifests with T cell dysregulation, inflammation and an uncoordinated adaptive immune response to SARS-CoV-2. Nature Immunology 2024 25:2 25, 218–225 (2024).

9. Woodruff, M. C. et al. Chronic inflammation, neutrophil activity, and autoreactivity splits long COVID. Nature Communications 2023 14:1 14, 4201-(2023).

10. Talla, A. et al. Persistent serum protein signatures define an inflammatory subcategory of long COVID. Nature Communications 2023 14:1 14, 3417-(2023).

11. Liew, F. et al. Large-scale phenotyping of patients with long COVID post-hospitalization reveals mechanistic subtypes of disease. Nature Immunology 2024 25:4 25, 607–621 (2024).

12. Stojanovic, M., et al. Vascular Complications of Long COVID—From Endothelial Dysfunction to Systemic Thrombosis: A Systematic Review. Int. J. Mol. Sci. 27, 433 (2026).

13. Pretorius, E. et al. Prevalence of symptoms, comorbidities, fibrin amyloid microclots and platelet pathology in individuals with Long COVID/Post-Acute Sequelae of COVID-19 (PASC). Cardiovascular Diabetology 2022 21:1 21, 148-(2022).

14. Su, Y. et al. Multiple early factors anticipate post-acute COVID-19 sequelae. Cell 185, 881–895.e20 (2022).

15. Gold, J. E., Okyay, R. A., Licht, W. E. & Hurley, D. J. Investigation of Long COVID Prevalence and Its Relationship to Epstein-Barr Virus Reactivation. Pathogens 2021, Vol. 10, Page 763 10, 763 (2021).

16. Finlay, J. B. et al. Persistent post-COVID-19 smell loss is associated with immune cell infiltration and altered gene expression in olfactory epithelium. Sci. Transl. Med. 14, (2022).

17. Kanth, S. M. et al. Longitudinal analysis of the lung proteome reveals persistent repair months after mild to moderate COVID-19. Cell Rep. Med. 5, 101642 (2024).

18. Phetsouphanh, C. et al. Immunological dysfunction persists for 8 months following initial mild-to-moderate SARS-CoV-2 infection. Nature Immunology 2022 23:2 23, 210–216 (2022).

19. Korobova, Z. R., et al. T Cell Dynamics in COVID-19, Long COVID and Successful Recovery. Int. J. Mol. Sci. 26, 7258 (2025).

20. Zheng, T. et al. T cell-driven sustained inflammation and immune dysregulation mimicking immunosenescence for up to three years post-COVID-19. Immunity & Inflammation 1, 11 (2025).

21. Rowntree, L. C. et al. SARS-CoV-2-specific CD8+ T cells from people with long COVID establish and maintain effector phenotype and key TCR signatures over 2 years. Proc. Natl. Acad. Sci. U. S. A. 121, e2411428121 (2024).

22. Gao, Y. et al. Identification of soluble biomarkers that associate with distinct manifestations of long COVID. Nature Immunology 2025 26:5 26, 692–705 (2025).

23. Galán, M. et al. Persistent Overactive Cytotoxic Immune Response in a Spanish Cohort of Individuals With Long-COVID: Identification of Diagnostic Biomarkers. Front. Immunol. 13, 848886 (2022).

24. Sommen, S. L. et al. Long COVID: Deep single-cell immunophenotyping and machine learning reveal a general signature for fatigue. Journal of Translational Medicine 2026 24:1 24, 736-(2026).

25. Dobaño, C. et al. Eleven-month longitudinal study of antibodies in SARS-CoV-2 exposed and naïve primary health care workers upon COVID-19 vaccination. Immunology 167, 528–543 (2022).

26. Martín Pérez, C., et al. Determinants of antibody levels and protection against omicron BQ.1/XBB breakthrough infection. Communications Medicine *2025 5:1* **5**, 1–13 (2025).

27. World Health Organization. Global Surveillance for COVID-19 Caused by Human Infection with COVID-19 Virus: Interim Guidance, 20 March 2020. (2020).

28. Sallusto, F., Lenig, D., Förster, R., Lipp, M. & Lanzavecchia, A. Two subsets of memory T lymphocytes with distinct homing potentials and effector functions. Nature 401, 708–712 (1999).

29. Acosta-Rodriguez, E. V. et al. Surface phenotype and antigenic specificity of human interleukin 17-producing T helper memory cells. Nat. Immunol. 8, 639–646 (2007).

30. Liu, W. et al. CD127 expression inversely correlates with FoxP3 and suppressive function of human CD4+ T reg cells. J. Exp. Med. 203, 1701–1711 (2006).

31. Morita, R. et al. Human Blood CXCR5+CD4+ T Cells Are Counterparts of T Follicular Cells and Contain Specific Subsets that Differentially Support Antibody Secretion. Immunity 34, 108–121 (2011).

32. Dan, J. M. et al. Immunological memory to SARS-CoV-2 assessed for up to 8 months after infection. Science 371, (2021).

33. Kumar, B. V., Connors, T. J. & Farber, D. L. Human T Cell Development, Localization, and Function throughout Life. Immunity 48, 202–213 (2018).

34. Dobaño, C. et al. Highly sensitive and specific multiplex antibody assays to quantify immunoglobulins M, A, and G against SARS-CoV-2 antigens. J. Clin. Microbiol. 59, (2021).

35. Dobaño, C. et al. Immunogenicity and crossreactivity of antibodies to the nucleocapsid protein of SARS-CoV-2: utility and limitations in seroprevalence and immunity studies. Translational Research 232, 60–74 (2021).

36. Ortega, N. et al. Seven-month kinetics of SARS-CoV-2 antibodies and role of pre-existing antibodies to human coronaviruses. Nature Communications 2021 12:1 12, 1–10 (2021).

37. Hofner, B., Boccuto, L. & Göker, M. Controlling false discoveries in high-dimensional situations: boosting with stability selection. BMC Bioinformatics 16, 144 (2015).

38. Weninger, W., Crowley, M. A., Manjunath, N. & Von Andrian, U. H. Migratory Properties of Naive, Effector, and Memory Cd8+ T Cells. Journal of Experimental Medicine 194, 953–966 (2001).

39. Peluso, M. J. et al. Tissue-based T cell activation and viral RNA persist for up to 2 years after SARS-CoV-2 infection. Sci. Transl. Med. 16, (2024).

40. Izquierdo-Pujol, J., et al. Pediatric long COVID is characterized by myeloid CCR6 suppression and immune dysregulation. JCI Insight 11, (2026).

41. Cruz, T. et al. Persistence of a SARS-CoV-2 T-cell response in patients with long COVID and lung sequelae after COVID-19. ERJ Open Res. 9, (2023).

42. Klein, J. et al. Distinguishing features of long COVID identified through immune profiling. Nature 2023 623:7985 623, 139–148 (2023).

43. Ray, U. et al. Dysregulated NK-cell gene expression defines the enduring symptoms of long COVID-19. Front. Immunol. 17, 1720551 (2026).

44. Queiroz, M. A. F. et al. Cytokine Profiles Associated With Acute COVID-19 and Long COVID-19 Syndrome. Front. Cell. Infect. Microbiol. 12, 922422 (2022).

45. Nuber-Champier, A., Bréville, G., Lalive, P. H., Assal, F. & Péron, J. A. Immune-cognitive relationships across viral infections: A transnosological systematic review. Neurosci. Biobehav. Rev. 184, 106588 (2026).

46. Mendall, C. et al. Peripheral blood cytokines during early and post-acute stages of SARS-CoV-2 infection are associated with disease severity and long-term symptoms. Front. Immunol. 17, 1870109 (2026).

47. Iosef, C. et al. Plasma proteome of Long-COVID patients indicates HIF-mediated vasculo-proliferative disease with impact on brain and heart function. Journal of Translational Medicine 2023 21:1 21, 377-(2023).

48. Wei, Y. et al. Proteomic and metabolomic profiling of plasma uncovers immune responses in patients with Long COVID-19. Front. Microbiol. 15, (2024).

