## Supplementary Material for "Long COVID is associated with persistent alterations in global and SARS-CoV-2-specific T-cell immunity"

### Supplementary Methods

#### Distribution-based weighting procedure for recovered control selection

Recovered controls were selected from the CCC cohort using a distribution-based weighted selection procedure designed to obtain a control group with demographic and clinical characteristics comparable to those of the 181 participants with Long COVID. First, the distribution of relevant characteristics was calculated in the complete Long COVID cohort. These characteristics included age category, sex, hospitalization during acute COVID-19, smoking status, baseline comorbidities, number of SARS-CoV-2 infections, number of COVID-19 vaccine doses, time from symptom onset to blood sampling, and time since the last vaccine dose. For each candidate recovered control, a category-specific weight was assigned for each variable, corresponding to the proportion of Long COVID participants belonging to the same category. The individual component weights were multiplied to obtain an overall selection score, with higher scores indicating combinations of characteristics that were more representative of the Long COVID cohort.

### **a** Initial gating and lineage selection

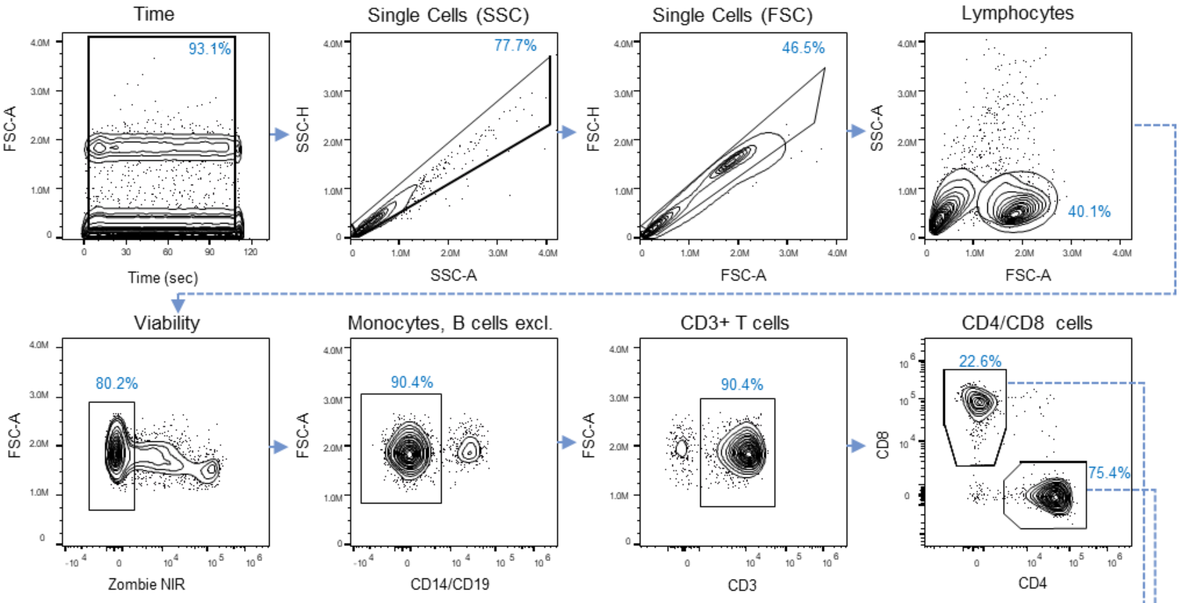



### **b** CD8 T cell subsets

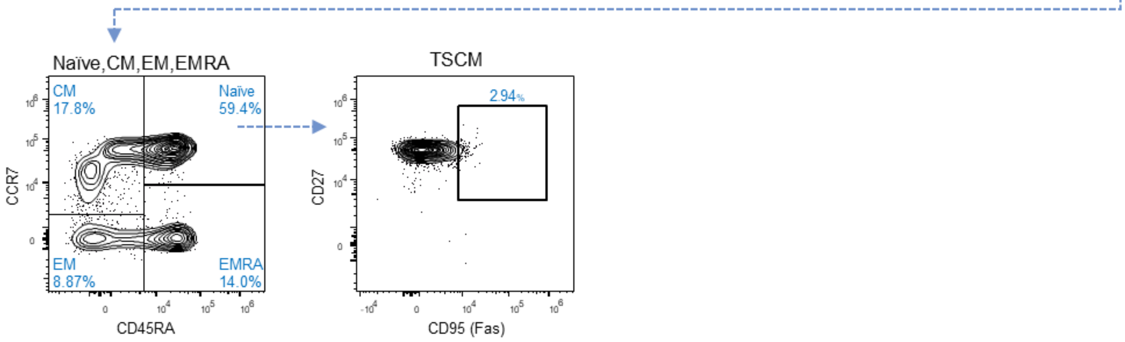



### **c** CD4 T cell subsets - Memory and helpers

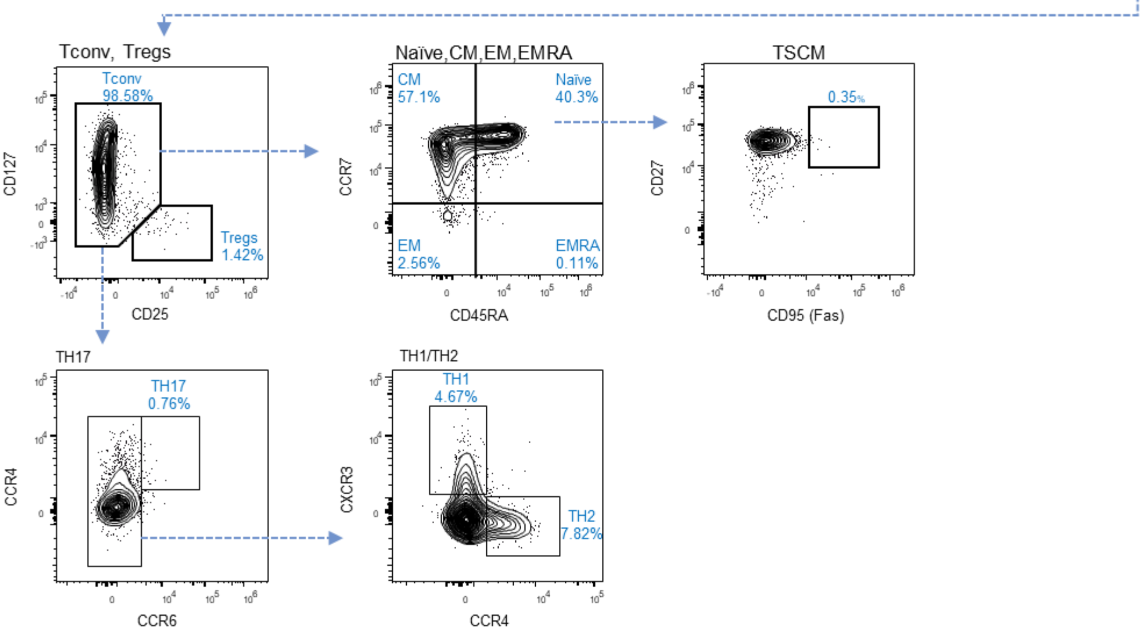

**d** CD4 T cell subsets - circulating TFH

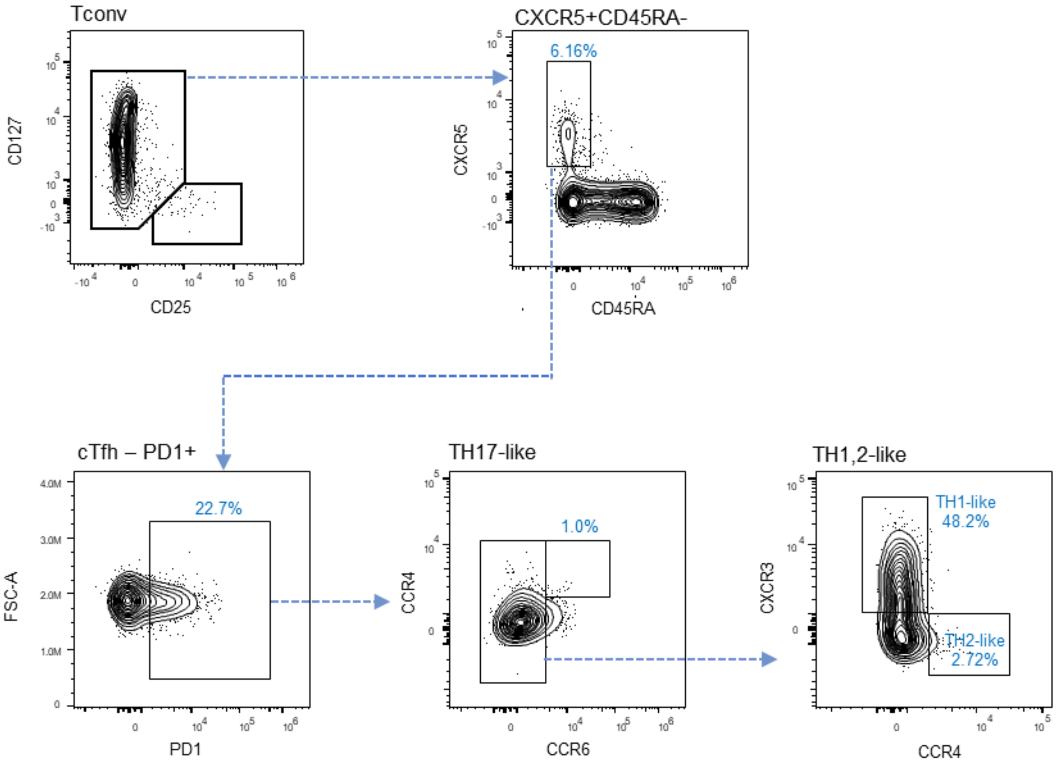


**Supplementary Figure 1.** Flow cytometry gating strategy for peripheral T-cell immunophenotyping. **a.** Sequential gating strategy used to identify peripheral T-cell populations. Events acquired during periods of stable flow were selected, followed by lymphocyte identification based on forward- and side-scatter properties. Doublets were excluded using FSC-H/FSC-A and SSC-H/SSC-A gating. Viable cells were identified as Zombie $NIR^-$, followed by exclusion of $CD14^+$ monocytes and $CD19^+$ B cells using a dump channel. $CD3^+$ T cells were subsequently separated into $CD4^+$ and $CD8^+$ T-cell subsets. **b.** Within $CD8^+$ T cells, differentiation subsets were defined according to CD45RA and CCR7 expression as naïve ($CD45RA^+CCR7^+$), central memory (CM; $CD45RA^-CCR7^+$), effector memory (EM; $CD45RA^-CCR7^-$), and terminal effector memory re-expressing CD45RA (EMRA; $CD45RA^+CCR7^-$). T memory stem cells (Tscm) were identified as $CD95^+CD27^+$ cells within the naïve compartment. **c.** Within $CD4^+$ T cells, regulatory T cells (Tregs) were identified as CD25hiCD127low/− cells, whereas conventional T cells (Tconv) were further classified into naïve, CM, EM, EMRA and Tscm subsets using CD45RA, CCR7, CD27 and CD95. Helper T-cell subsets were identified as Th1 ($CXCR3^+CCR4^-$), TH2 ($CXCR3^-CCR4^+$), and Th17 ($CCR4^+CCR6^+$) populations. **d.** Circulating T follicular helper (cTfh) cells were identified as $CXCR5^+PD\text{-}1^+$ cells within the $CXCR5^+CD45RA^-$ conventional $CD4^+$ T-cell compartment. $PD\text{-}1^+$ cTFH cells were further classified into TH1-like, Th2-like and Th17-like according to CXCR3, CCR4 and CCR6 expression.

### **a** Gating strategy of AIM-positive conventional $CD4^+$ T cells

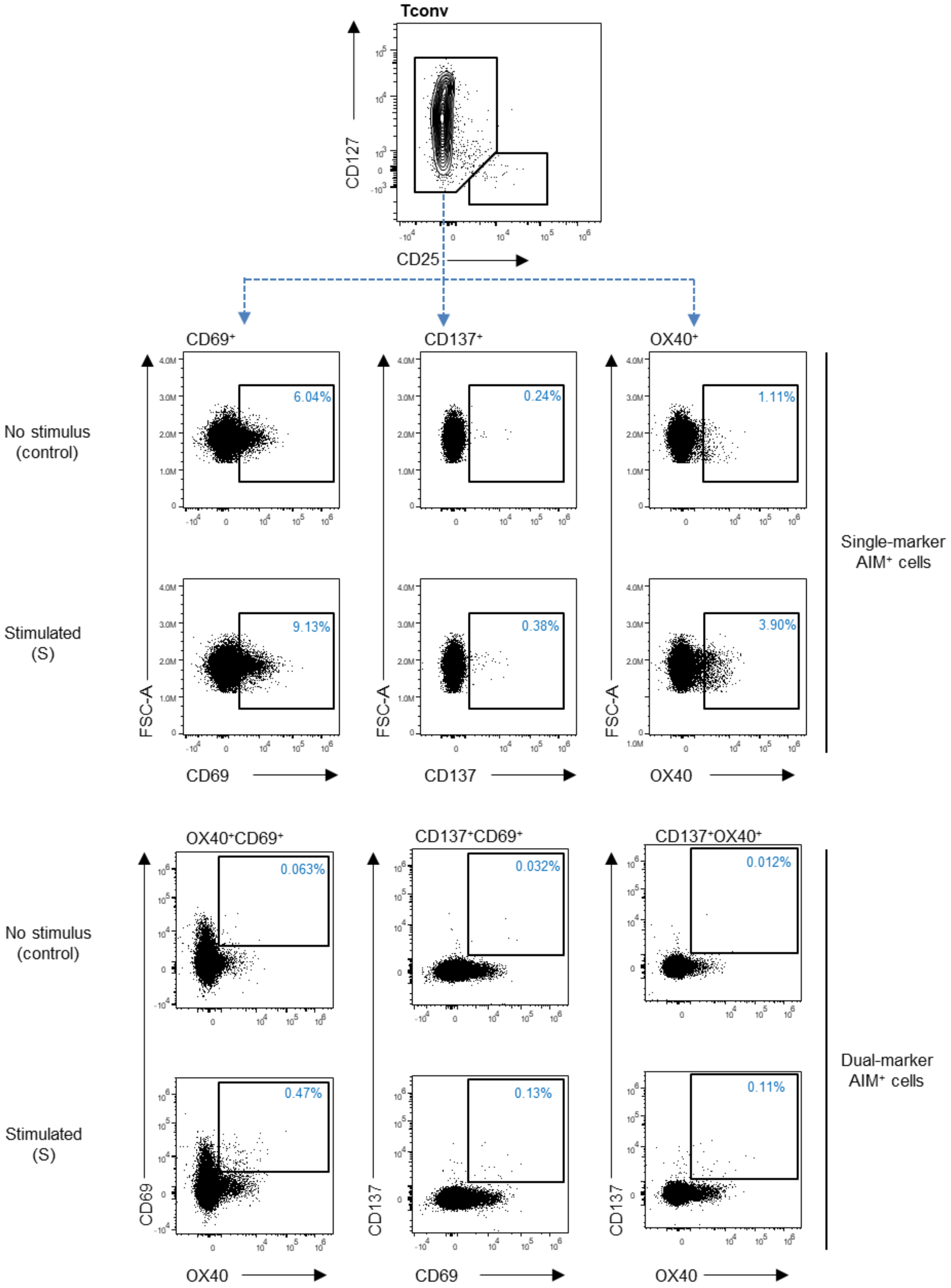

**b** AIM$^+$ TH1 cells

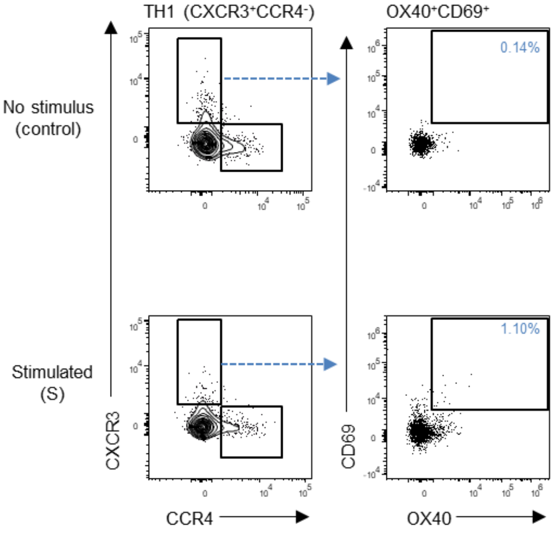


**c** AIM$^+$ TH2 cells

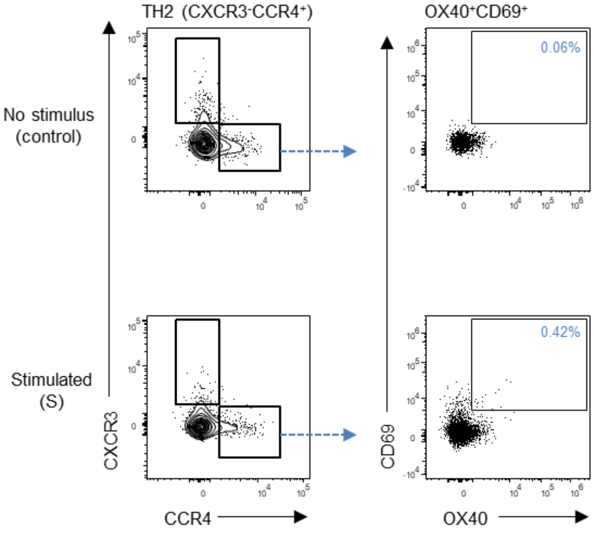


**d** AIM$^+$ TH17 cells

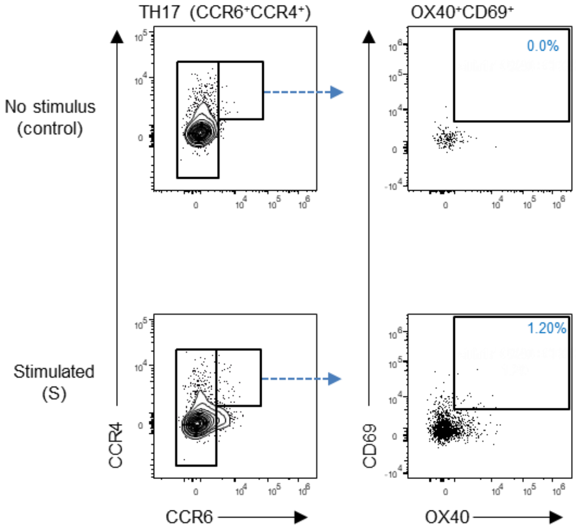

### **e** Gating strategy of $AIM^+$ Tregs

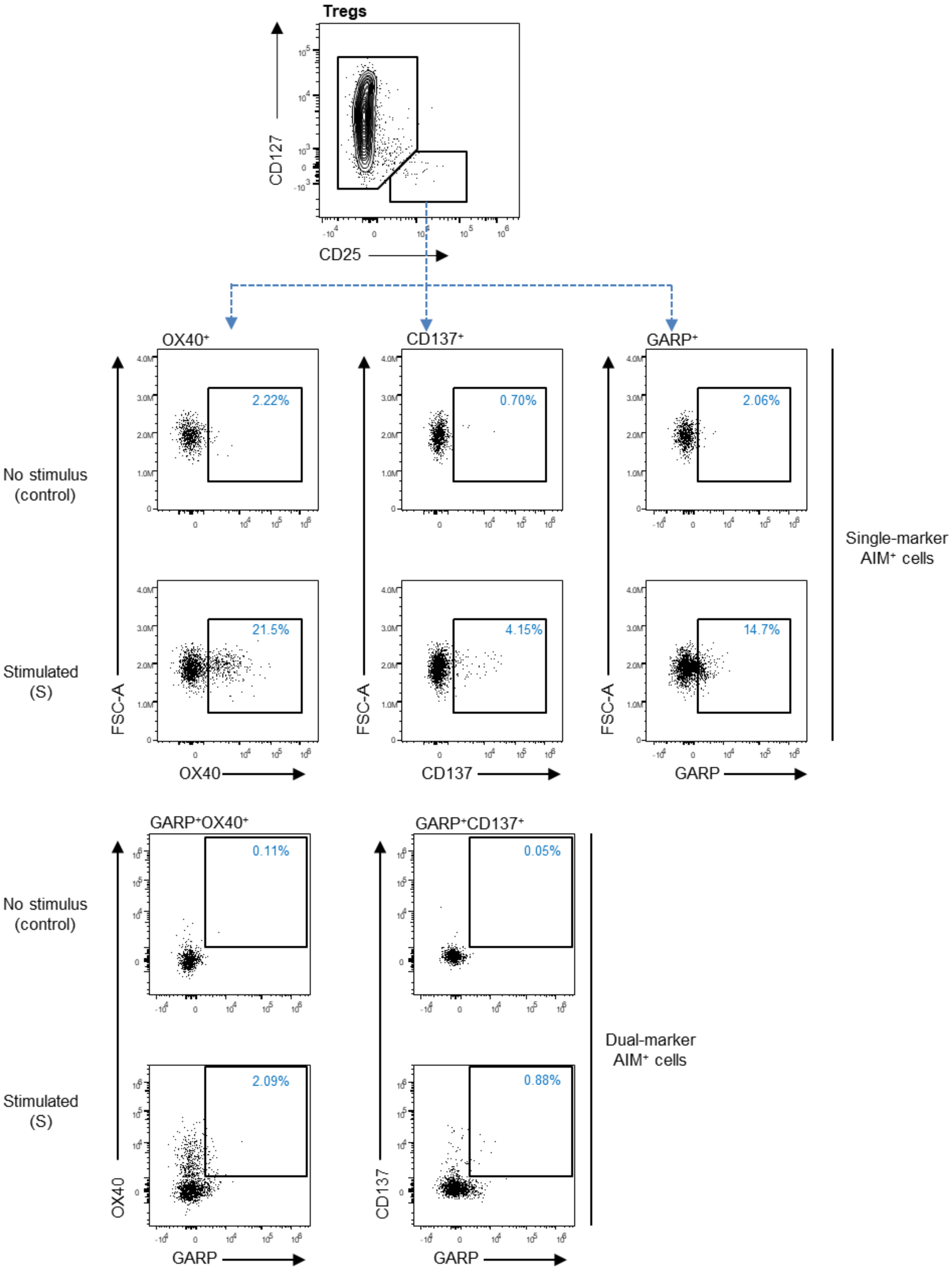


**Supplementary Figure 2. Flow cytometry gating strategy for identification of activation-induced marker (AIM)-positive $CD4^+$ T-cell subsets. a.** Conventional $CD4^+$ T cells were identified as described in Supplementary Fig. X. Antigen-specific activated conventional $CD4^+$ T cells were detected following in vitro stimulation with SARS-CoV-2 peptide pools using activation-induced marker (AIM) expression. Individual AIM-marker gates ($CD69^+$, $CD137^+$ and $OX40^+$) and dual AIM-marker gates ($CD69^+OX40^+$, $CD69^+CD137^+$ and $CD137^+OX40^+$) were established by comparison with the corresponding unstimulated control and subsequently applied to stimulated samples. **b–d.** AIM-positive helper T-cell subsets were identified by first gating on

Th1 ($CXCR3^{+}CCR4^{-}$), TH2 ($CXCR3^{-}CCR4^{+}$) and Th17 ($CCR4^{+}CCR6^{+}$) conventional $CD4^{+}$ T cells, respectively. Antigen-specific activated cells within each subset were identified by OX40 and CD69 co-expression using unstimulated controls to define gating boundaries. **e.** Regulatory T cells (Tregs) were identified as $CD25^{hi}CD127^{low/-}$ cells within the $CD4^{+}$ T-cell compartment. Antigen-specific activated Tregs were identified using individual AIM-marker gates ($GARP^{+}$, $CD137^{+}$ and $OX40^{+}$) and dual AIM-marker gates ($GARP^{+}OX40^{+}$ and $GARP^{+}CD137^{+}$), with gates established using the corresponding unstimulated controls and applied identically to stimulated samples. Representative plots from Spike (S)-stimulated samples are shown in all panels; identical gating strategies were applied to all stimulation conditions.

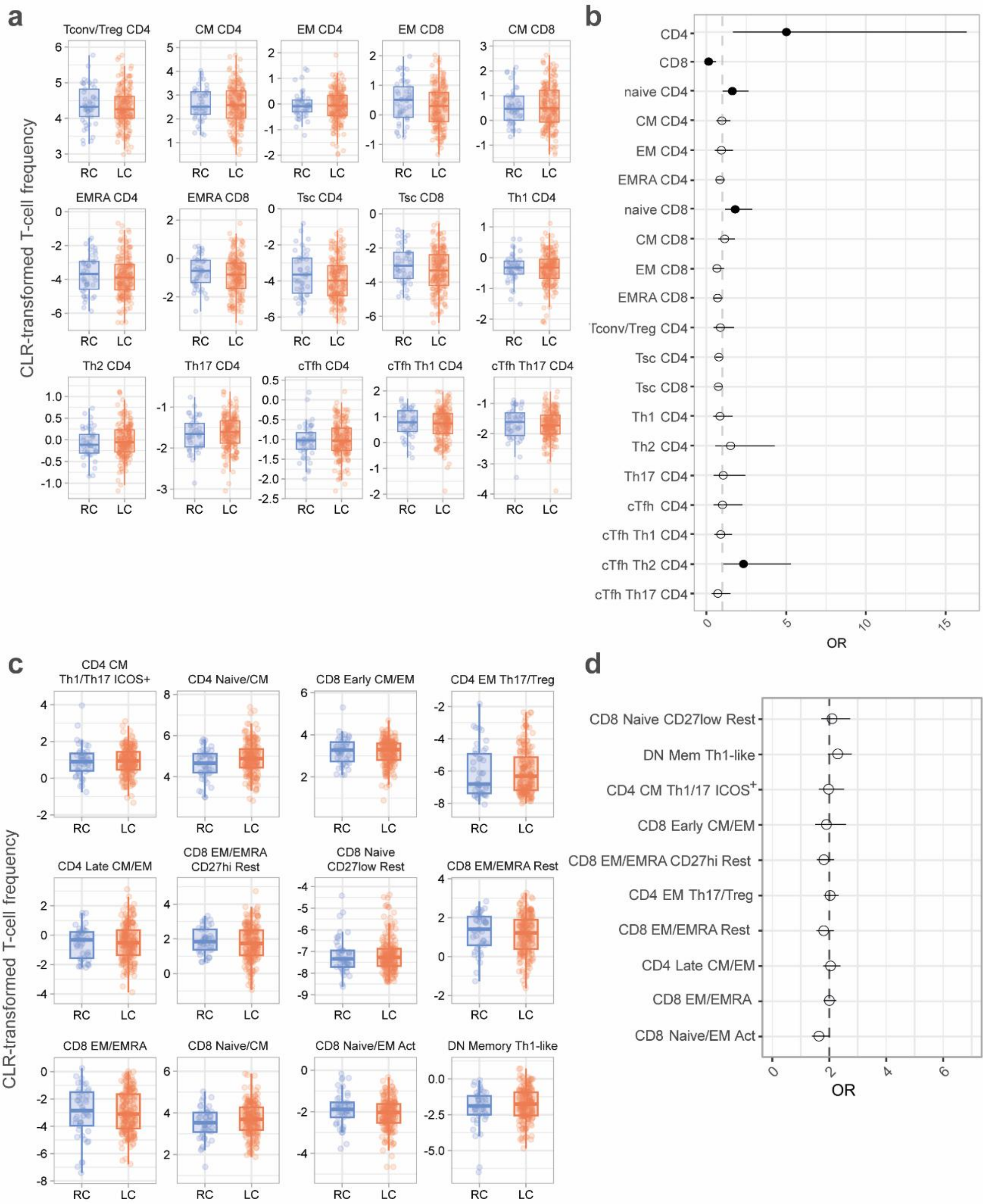



**Supplementary Figure 3. Associations of canonical and CD3$^+$ T-cell subsets with Long COVID status. a, c.** Comparison of CLR- or log-ratio-transformed frequencies of canonical T-cell subsets (a) and CLR-transformed CD3$^+$ T-cell metaclusters (c) between recovered controls (RC; blue) and participants with Long COVID (LC; orange). Points represent participants; center lines indicate medians, boxes the interquartile range (IQR), and whiskers 1.5 × IQR. Two-sided P values were calculated using unpaired Wilcoxon rank-sum tests. **b, d.** Associations of canonical T-cell subset (b) and CD3$^+$ T-cell metacluster (d) transformed frequencies with LC status, estimated using multivariable logistic regression (n = 225). Models were adjusted for age, sex, smoking status, comorbidities, and number of vaccine doses. Points and horizontal lines represent odds ratios (ORs) and 95% confidence intervals, respectively, per 1-unit increase in transformed frequency; dashed lines indicate OR = 1. CM, central memory; cTfh, circulating follicular helper T cells; EM, effector memory; EMRA, effector memory cells re-expressing CD45RA; Th, T helper; Tconv, conventional T cells; Tregs, regulatory T cells; Tsc, T stem cell memory.

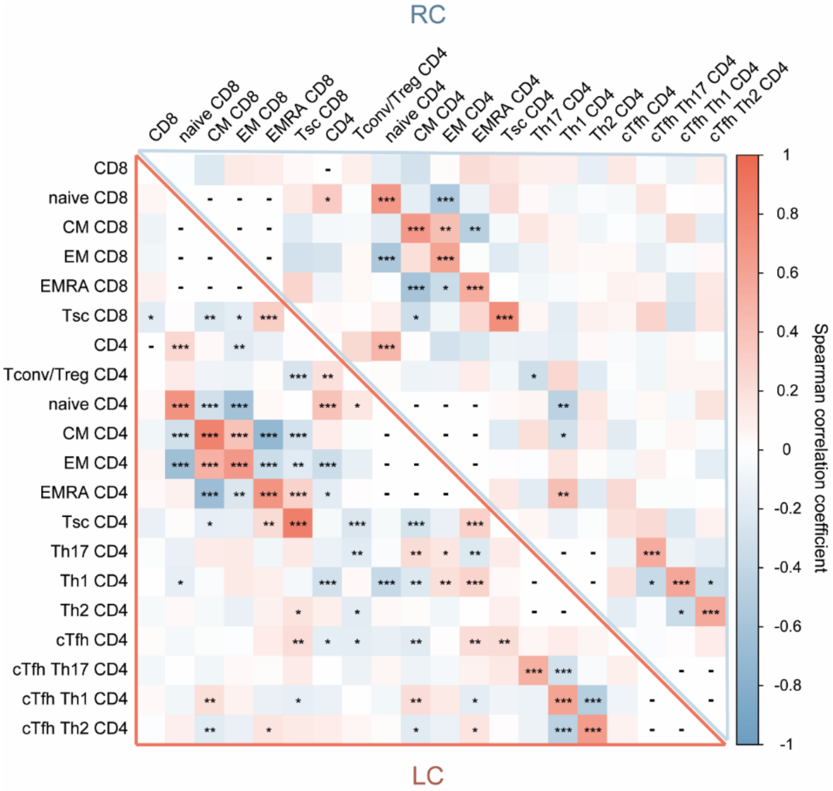


**Supplementary Figure 4. Correlation among unspecific T-cell subsets in Long COVID and recovered controls.** Spearman correlation matrices of CLR- and log-ratio-transformed frequencies of unspecific T-cell subsets in recovered controls (RC; upper triangle) and participants with Long COVID (LC; lower triangle). Only correlations between subsets belonging to different compositional branches of the T-cell hierarchy were evaluated and displayed. Color intensity indicates the Spearman correlation coefficient (ρ), with red and blue representing positive and negative correlations, respectively. Asterisks indicate significance ($P < 0.05$, $\mathbf{P} < 0.01$, $\boldsymbol{P} < 0.001$; two-sided Spearman correlation test). CM: central memory, EM: effector memory, EMRA: effector memory cells re-expressing CD45RA, Tsc: T stem cell memory, Tregs: regulatory T cells, Tconv: conventional T cells, Th: T helper, cTfh: circulating follicular helper T cells.

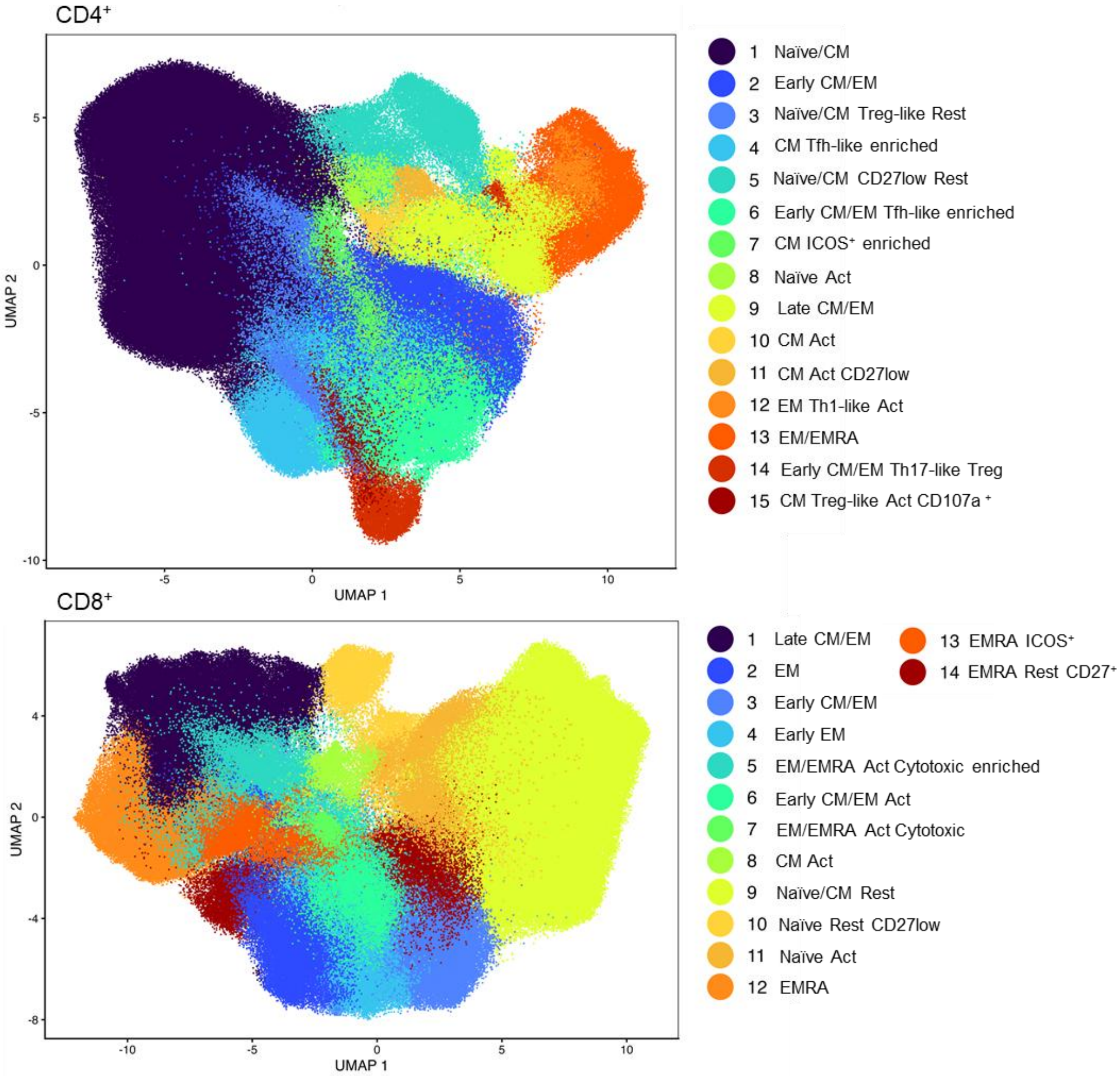


**Supplementary Figure 5. Unsupervised identification of T-cell populations by UMAP and FlowSOM clustering.** Uniform Manifold Approximation and Projection (UMAP) representations of the total CD4$^+$ T cells (top), and CD8$^+$ T cells (bottom). Analyses were performed using a balanced subset of 45 participants with Long COVID and 45 recovered controls. For each participant, 5,000 events were randomly sampled from each gated T-cell compartment, resulting in 450,000 pooled events per analysis. UMAP dimensionality reduction and FlowSOM clustering were performed using selected phenotypic and functional markers from the spectral flow cytometry panel. Each point represents an individual cell and is coloured according to its assigned FlowSOM metacluster. Metaclusters were manually annotated based on their relative marker-expression profiles. UMAP axes are dimensionless and reflect phenotypic similarity between cells.

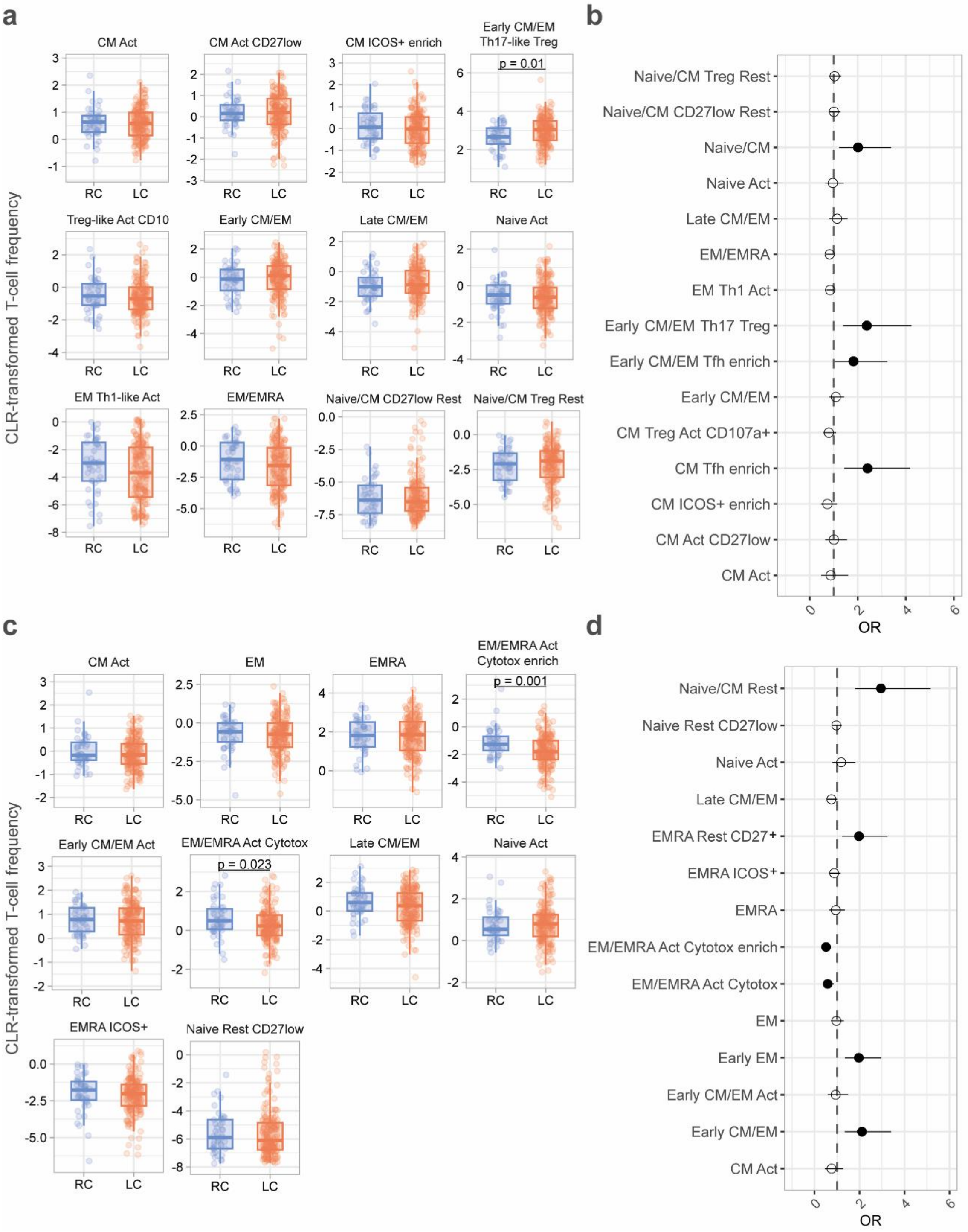


**Supplementary Figure 6. Associations of $CD4^+$ and $CD8^+$ T-cell metaclusters with Long COVID status. a, c.** Comparison of CLR-transformed frequencies of CLR-transformed CD4 T-cell metaclusters (a) and CLR-transformed CD8 T-cell metaclusters (c) between recovered controls (RC; blue) and participants with Long COVID (LC; orange). Points represent participants; center lines indicate medians, boxes the interquartile range (IQR), and whiskers 1.5 × IQR. Two-sided P values were calculated using unpaired Wilcoxon rank-sum tests. **b, d.** Associations of CLR-transformed CD4 T-cell metaclusters (b) and CLR-transformed CD8 T-cell metaclusters (d) transformed frequencies with LC status, estimated using multivariable logistic regression (n = 225). Models were adjusted for age, sex, smoking status, comorbidities, and number of vaccine doses. Points and horizontal lines represent odds ratios (ORs) and 95% confidence intervals, respectively, per 1-unit increase in transformed frequency; dashed lines indicate OR = 1. CM, central memory; cTfh, circulating follicular helper T cells; EM, effector memory; EMRA, effector memory cells re-expressing CD45RA; Th, T helper; Tconv, conventional T cells; Tregs, regulatory T cells; Tsc, T stem cell memory.

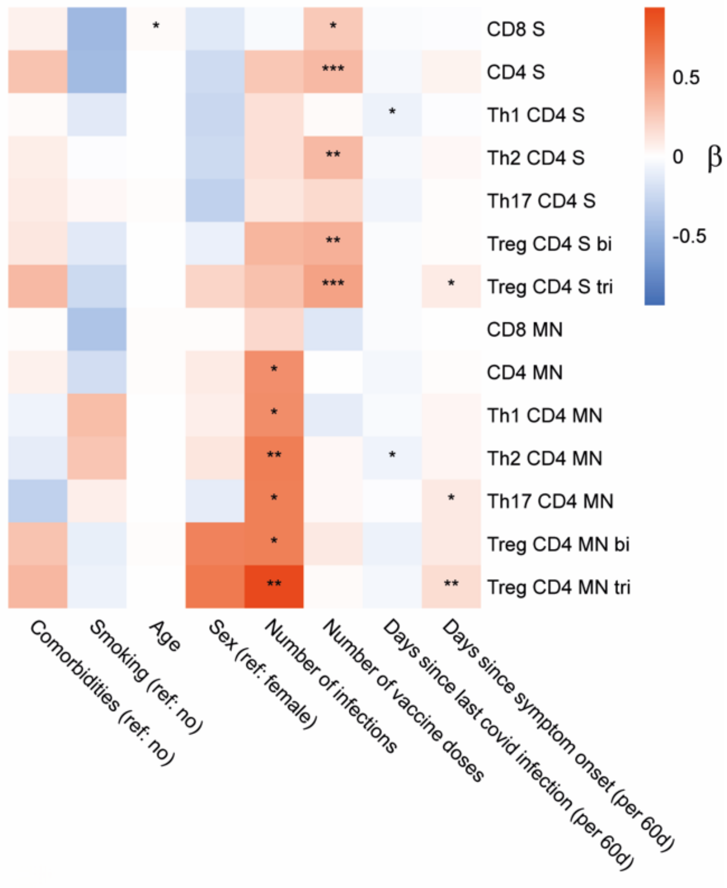


**Supplementary Figure 7. Association of clinicodemographic factors with unspecific and SARS-CoV-2-specific T-cell subset frequencies.** Multivariable linear regression analyses of logit-transformed frequencies of SARS-CoV-2-specific ($AIM^+$) T-cell subsets following stimulation with Spike (S) or membrane/nucleocapsid (MN) peptide pools (n = 225). Heatmap colors indicate regression coefficients ($\beta$), with red and blue representing positive and negative associations, respectively. Asterisks denote significance (* $P < 0.05$, ** $P < 0.01$, *** $P < 0.001$). Comorbidity models were adjusted for age, sex, smoking status, number of vaccine doses, and number of SARS-CoV-2 infections. Smoking status models were adjusted for age and sex. Age models were adjusted for sex, and sex models were adjusted for age. Number of infections models were adjusted for age, sex, smoking status, comorbidities, and number of vaccine doses. Number of vaccine doses models were adjusted for age, sex, smoking status, comorbidities, and number of infections. Time since last SARS-CoV-2 infection models were adjusted by age, sex, comorbidities, smoking, number of SARS-CoV-2 infections. Time since symptom onset models were adjusted age, sex, comorbidities, smoking, and having received a vaccine before LC infection. The latter was restricted for participants with long COVID (n = 180). $\beta$ coefficients represent the expected additive change in transformed T-cell frequency per unit increase in the corresponding variable. For time-related variables, $\beta$ coefficients correspond to a 60-day increase. Treg bi: $GARP^+$ $CD137^+$, Treg tri: $GARP^+$ $CD137^+$ $OX40^+$.

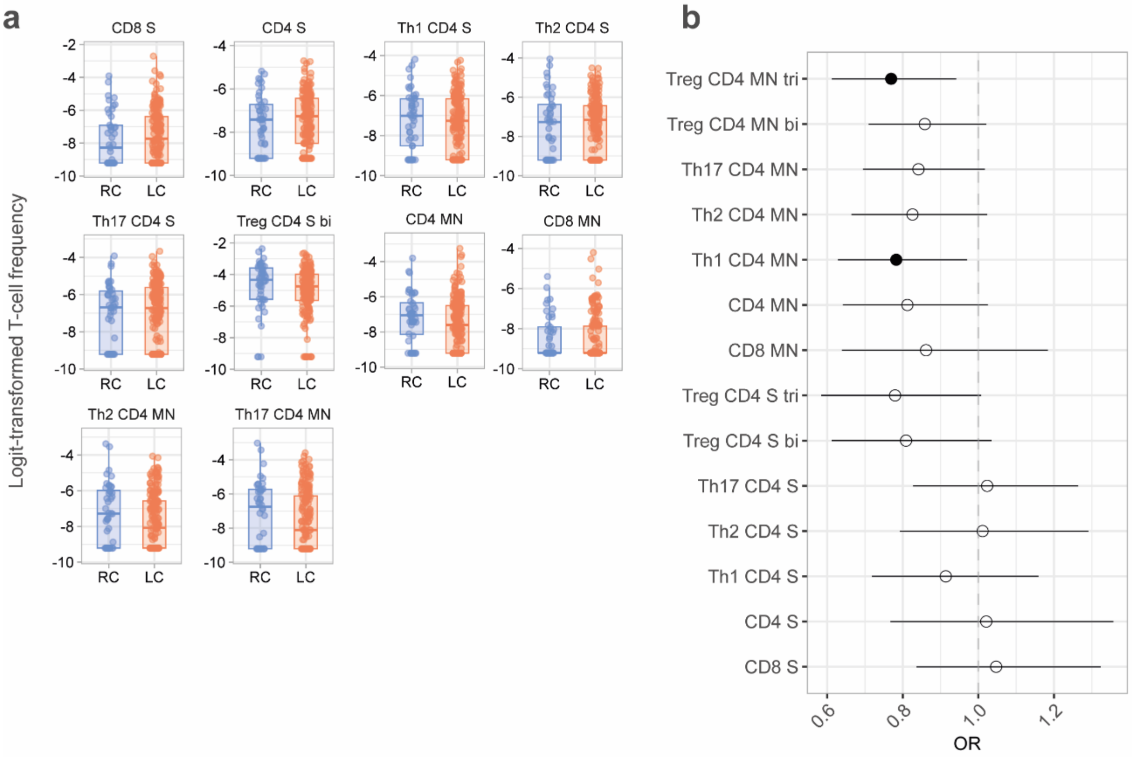


**Supplementary Figure 8. Differences in SARS-CoV-2-specific ($AIM^+$) T-cell subsets between Long COVID participants and recovered controls. a.** Comparison of logit-transformed T-cell subset frequencies between recovered controls (RC, blue) and participants with Long COVID (LC, red). Center lines indicate medians, boxes represent the interquartile range (IQR), and whiskers extend to 1.5 × IQR. Two-sided *P* values were calculated using unpaired Wilcoxon rank-sum tests. **b.** Association between T-cell subset frequencies and Long COVID status estimated using multivariable logistic regression (n = 225). Models were adjusted for age, sex, smoking status, comorbidities, and number of vaccine doses. Odds ratios (ORs) and 95% confidence intervals are shown for a 1-unit increase in logit-transformed frequency. Tregs: regulatory T cells, Th: T helper, S: spike, MN: membrane + nucleocapsid, Treg bi: $GARP^+$ $CD137^+$, Treg tri: $GARP^+$ $CD137^+$ $OX40^+$.

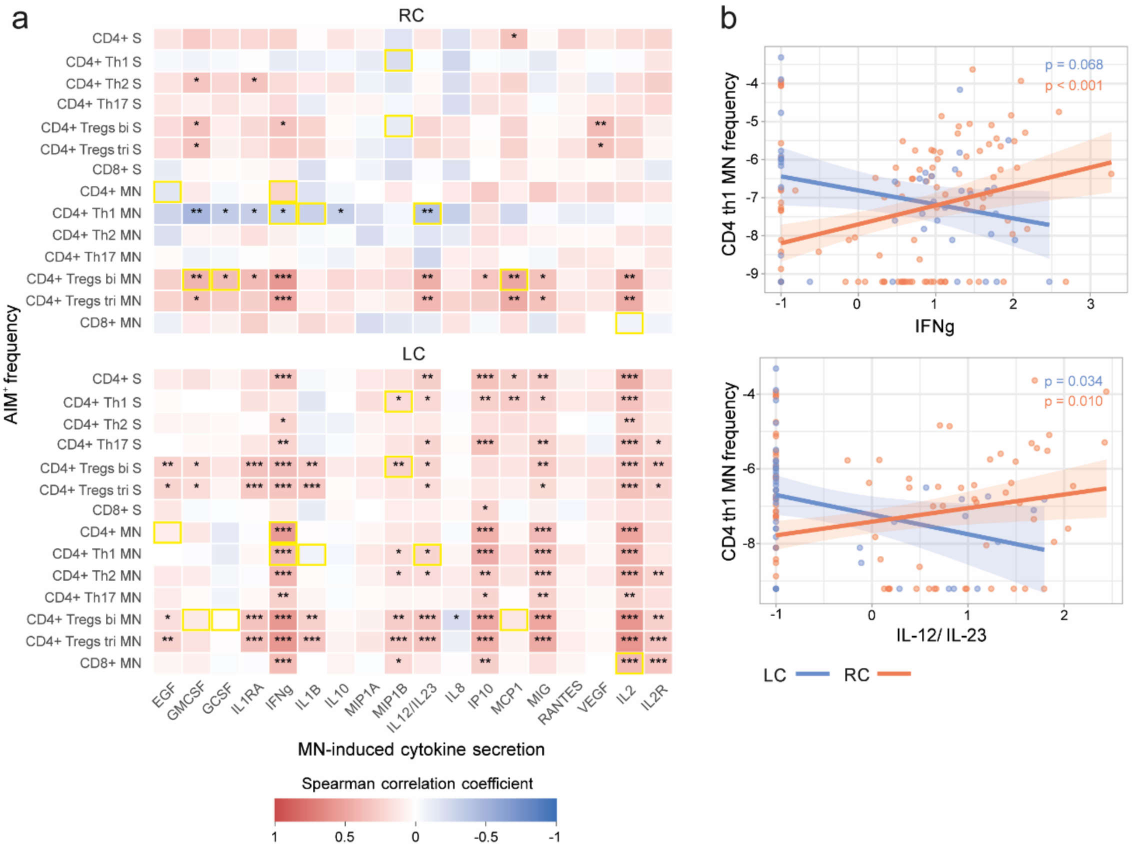


**Supplementary Figure 9. Associations between SARS-CoV-2-specific $AIM^+$ T-cell responses and MN-induced cytokine secretion. a.** Spearman correlation matrices showing associations between logit-transformed frequencies of SARS-CoV-2-specific $AIM^+$ $CD4^+$ and $CD8^+$ T-cell subsets following stimulation with Spike (S) or combined membrane and nucleocapsid (MN) peptide pools and $\log_{10}$-transformed MN-induced cytokine secretion, calculated as the cytokine concentration in MN-stimulated PBMC culture supernatants minus that in unstimulated control supernatants. Correlations are shown separately for RC and LC participants. Color indicates the Spearman correlation coefficient ($\rho$), with red representing positive and blue representing negative correlations. Asterisks indicate significant associations based on two-sided Spearman correlation tests ($*P < 0.05$, $**P < 0.01$, and $***P < 0.001$). Correlations were calculated using available participant pairs for each $AIM^+$ T-cell–cytokine combination (RC n = 32 – 45, LC n = 84 – 116). Yellow boxes highlight pairwise associations for which the relationship between $AIM^+$ T-cell frequency and cytokine secretion differed significantly according to LC status, as assessed using linear regression models containing an interaction term between LC status and cytokine concentration (P interaction $< 0.05$). **b**. Representative associations between MN-specific $CD4^+$ Th1 frequencies and MN-induced IFN-$\gamma$ or IL-12/IL-23 secretion in RC and LC participants. Lines represent group-specific linear regression fits, shaded areas indicate 95% confidence intervals, and points represent individual participants. Colored P values indicate the significance of the regression slope within each group. AIM, activation-induced marker; LC, Long COVID; MN, membrane and nucleocapsid; PBMC, peripheral blood mononuclear cell; RC, recovered control; S, Spike; Th, T helper; Treg, regulatory T cell; Treg bi, $GARP^+CD137^+$ Tregs; Treg tri, $GARP^+CD137^+OX40^+$ Tregs.

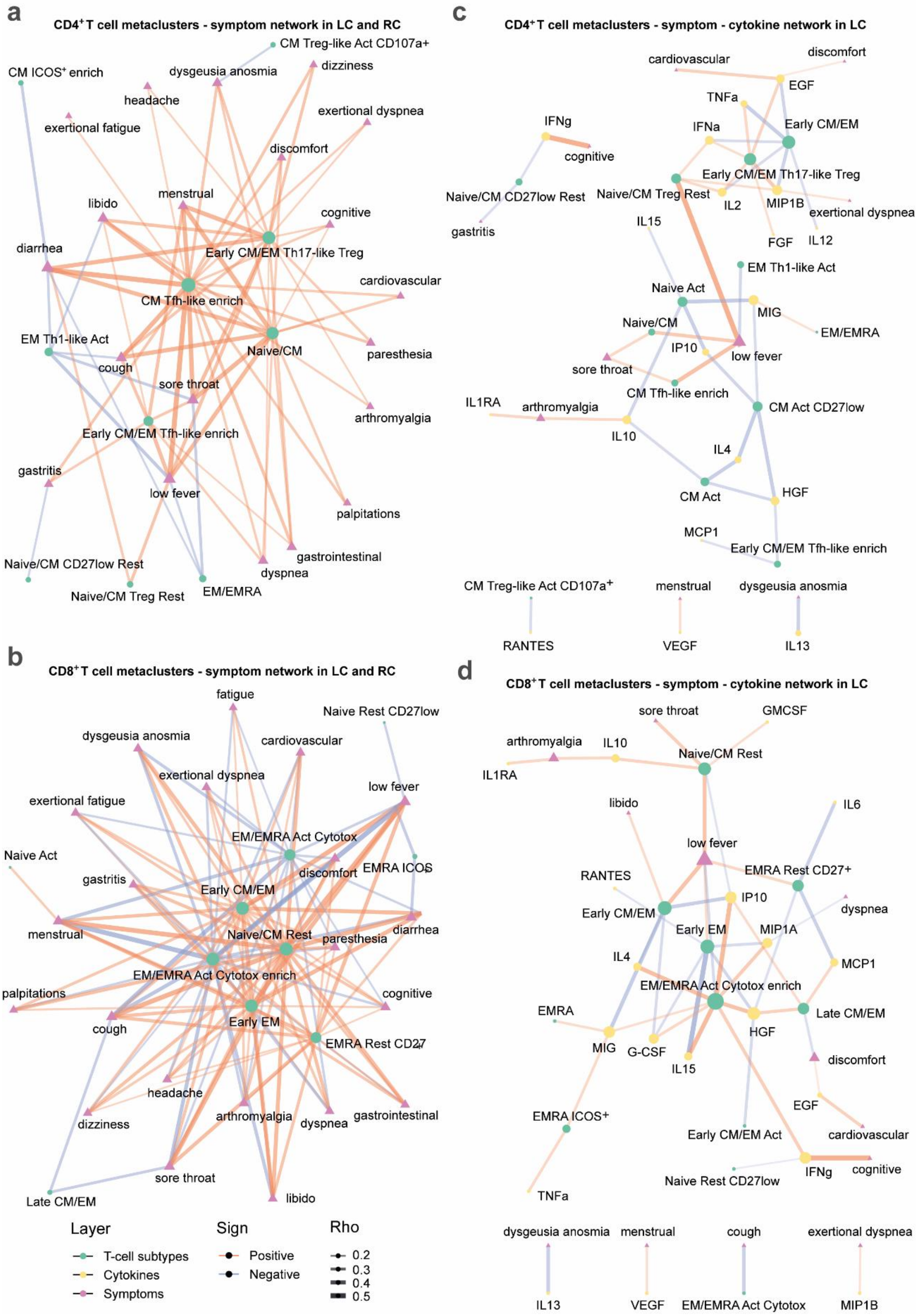


**Supplementary Figure 10. Alterations in $CD4^+$ and $CD8^+$ T-cell metaclusters, and their associations with cytokines and symptoms in Long COVID. a, b.** Residualized multilayer correlation networks integrating symptoms with $CD4^+$ T-cell metaclusters (a) or $CD8^+$ T-cell metaclusters (b) across recovered controls and participants with Long COVID (n = 225). Symptom nodes represent the presence or absence of individual Long COVID symptoms.

Continuous and binary variables were adjusted for age, sex, smoking status, comorbidities, and number of vaccine doses using linear regression or logistic regression, respectively. Edges represent Spearman correlations between residuals from different data layers and were retained after bootstrap-based stability filtering (B = 200). **c, d.** Residualized multilayer correlation networks integrating symptoms, cytokines, and $CD4^+$ T-cell metaclusters (c) or $CD8^+$ T-cell metaclusters (d) among participants with Long COVID (n = 140). Symptom nodes represent the presence or absence of individual Long COVID symptoms. Covariate adjustment and correlation and stability analyses were performed as described for (a, b). In (a–d), node colors indicate data layers: T-cell subsets (green), cytokines (yellow), and symptoms (pink). Edge colors indicate positive (orange) or negative (blue) associations, and edge widths are proportional to the median bootstrap Spearman correlation coefficient (ρ). CM, central memory; EM, effector memory; EMRA, effector memory cells re-expressing CD45RA; LC, Long COVID; RC, recovered control; Th, T helper.

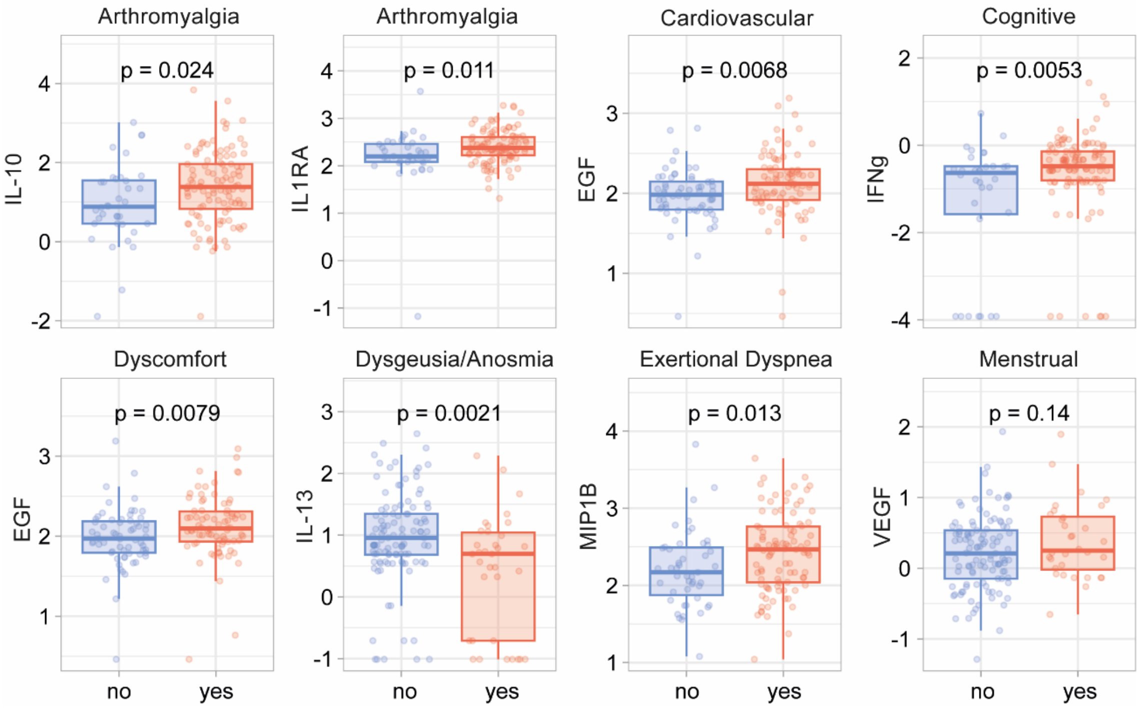


**Supplementary Figure 11. Associations between circulating cytokine levels and Long COVID symptoms.**

$Log_{10}$-transformed cytokine concentrations are shown according to the absence (no) or presence (yes) of selected Long COVID symptoms among participants with Long COVID (n = 140, n = 118 for Menstrual). Each panel represents a symptom–cytokine pair identified in the multilayer correlation analysis. Center lines indicate medians, boxes represent the interquartile range (IQR), and whiskers extend to 1.5 × IQR. Two-sided *P* values were calculated using unpaired Wilcoxon rank-sum tests.

**Supplementary Table 1.** Antibodies used for spectral flow cytometry

| Marker | Fluorochrome | Clone | Vendor | Catalog No. | Working dilution* |
| --- | --- | --- | --- | --- | --- |
| Zombie NIR | Zombie NIR | - | BioLegend | 423105 | 1:4000 |
| CD14 | BV510 | M5E2 | BD | 740163 | 1.25 µL |
| CD19 | BV510 | HIB19 | BD | 740164 | 1.25 µL |
| CD3 | AF700 | UCHT1 | Thermo Fischer | 56-0038-42 | 1.25 µL |
| CD4 | BV605 | RPA-T4 | BD | 562658 | 2.5 µL |
| CD8a | BV650 | RPA-T8 | BioLegend | 301042 | 1.25 µL |
| CD45RA | BV421 | HI100 | BioLegend | 304130 | 0.625 µL |
| CCR7 | FITC | G043H7 | BioLegend | 353216 | 1.25 µL |
| CD27 | BV480 | L128 | BD | 566139 | 1.25 µL |
| CD95 | BV785 | DX2 | BioLegend | 305646 | 1.25 µL |
| CXCR3 | BUV615 | 1C6 | BD | 751126 | 2.5 µL |
| CCR4 | BUV395 | 1G1 | BD | 744142 | 2.5 µL |
| CCR6 | BV750 | 11A9 | BD | 747381 | 2.5 µL |
| CXCR5 | APC Fire 810 | J252D4 | BioLegend | 356956 | 2.5 µL |
| CD69 | PE | FN50 | BD | 555531 | 2.5 µL |
| CD137 | APC | 4B4-1 | BioLegend | 309810 | 0.625 µL |
| OX40 | PE-Cy7 | Ber-ACT35 | BioLegend | 350012 | 0.625 µL |
| CD25 | PE-eFluor 610 | BC96 | Thermo Fisher | 61-0259-42 | 2.5 µL |
| CD127 | Spark NIR 685 | A019D5 | BioLegend | 351362 | 1.25 µL |
| GARP | RB586 | 7B11 | BD | 753845 | 1.25 µL |
| PD-1 | BUV737 | EH12.1 | BD | 612791 | 1.25 µL |
| ICOS | PE-Cy5.5 | 669238 | Novus | MAB69752PECY55 | 1.25 µL |
| TIM-3 | BV711 | 7D3 | BD | 565566 | 1.25 µL |
| LAG-3 | PE-Cy5 | 11C3C65 | BioLegend | 369346 | 1.25 µL |
| CTLA-4 | RB705 | BNI3 | BD | 570590 | 1.25 µL |
| CD107a | RB780 | H4A3 | BD | 569112 | 0.625 µL |

*Working dilution refers to the volume of antibody used per $1 \times 10^6$ cells in a final staining volume of 100 µL.

**Supplementary Table 2.** Comparison of the unselected Long COVID subset (n = 136) and the subset selected for unsupervised spectral flow cytometry analyses (n = 45).

| Variable | Long COVID (n = 136) | Selected Long COVID (n = 45) | P value |
|---|---|---|---|
| **Age**, median [IQR] | 49.0 [12] | 48.0 [14] | 0.655 |
| **Sex**[a] | | | 0.170 |
| Female | 115 (84.6%) | 34 (75.5%) | |
| Male | 21 (15.4%) | 11 (24.4%) | |
| **Baseline comorbidities**[a] | | | 0.129 |
| No | 84 (61.8%) | 22 (48.9%) | |
| Yes | 52 (38.2%) | 23 (51.1%) | |
| **Smoking status**[b] | | | < 0.001 |
| Ever smoker | 71 (52.2%) | 10 (22.2%) | |
| Non-smoker | 65 (47.8%) | 35 (77.8%) | |
| **Hospitalization**[a] | | | 0.682 |
| No | 108 (79.4%) | 37 (82.2%) | |
| Yes | 28 (20.6%) | 8 (17.8%) | |
| **Number of vaccine doses**[a] | | | 0.005 |
| 0 | 12 (8.8%) | 9 (20.0%) | |
| 1 | 34 (25.0%) | 17 (37.7%) | |
| 2 | 80 (58.8%) | 13 (28.8%) | |
| 3 | 10 (7.3%) | 6 (13.3%) | |
| **Number of infections**[b] | | | 0.041 |
| 1 | 97 (71.3%) | 37 (82.2%) | |
| 2 | 39 (28.7%) | 7 (15.6%) | |
| 3 | 0 (0.0%) | 1 (2.2%) | |
| Days since symptom onset, median [IQR] | 598.0 [222] | 520.0 [134] | 0.028 |
| Days since last vaccination, median [IQR] | 144.5 [110.4] | 149.5 [130.5] | 0.539 |
| Days since last infection, median [IQR] | 538.5 [299.2] | 427.0 [320] | 0.579 |

Data are presented as median [IQR] or n (%), as appropriate. Continuous variables were compared using the Wilcoxon rank-sum test, while categorical variables were compared using [a]Pearson’s chi-squared test or [b]Fisher’s test.

**Supplementary Table 3.** Baseline demographic and clinical characteristics of participants included in the unsupervised spectral flow cytometry analysis.

| Variable | Recovered controls (n = 45) | Long COVID (n = 45) | P value |
|---|---|---|---|
| **Age**, median [IQR] | 47.8 [10.5] | 48.8 [14] | 0.676 |
| **Sex**[a] | | | 0.612 |
| Female | 36 (80.0%) | 34 (75.5%) | |
| Male | 9 (20.0%) | 11 (24.4%) | |
| **Baseline comorbidities**[a] | | | 0.833 |
| No | 21 (46.7%) | 22 (48.9%) | |
| Yes | 24 (53.3%) | 23 (51.1%) | |
| **Smoking status**[b] | | | 0.468 |
| Ever smoking | 13 (28.9%) | 10 (22.2%) | |
| No smoking | 32 (71.1%) | 35 (77.8%) | |
| **Hospitalization**[b] | | | 0.030 |
| **No** | 44 (97.8%) | 37 (82.2%) | |
| **Yes** | 1 (2.2%) | 8 (17.8%) | |
| **Number of vaccine doses**[a] | | | 0.863 |
| 0 | 10 (22.2%) | 9 (20.0%) | |
| 1 | 14 (31.1%) | 17 (37.8%) | |
| 2 | 16 (35.6%) | 13 (28.9%) | |
| 3 | 5 (11.1%) | 6 (13.3%) | |
| **Number of infections**[b] | | | 1 |
| 1 | 37 (82.2%) | 37 (82.2%) | |
| 2 | 7 (15.6%) | 7 (15.6%) | |
| 3 | 1 (2.2%) | 1 (2.2%) | |
| **Days since symptom onset** | 506 [347] | 520 [381] | 0.255 |
| **Days since last vaccine dose** | 142 [107.8] | 149 [130.5] | 0.589 |
| **Days since last COVID infection** | 464 [300] | 427 [320] | 0.566 |

Data are presented as mean (SD), median [IQR], or n (%), as appropriate. Continuous variables were compared using the Wilcoxon rank-sum test, while categorical variables were compared using [a]Pearson’s chi-squared test or [b]Fisher’s test.
